# Cross-platform harmonization of plasma p-tau217 by quantile mapping for amyloid PET status in the ADNI Cohort

**DOI:** 10.64898/2026.12.28.26371580

**Authors:** Hassan Ghaith, Ahmed Nadhim, the Alzheimer’s Disease Neuroimaging Initiative

**Affiliations:** Shahid Beheshti University of Medical Sciences, Tehran, Iran

**Author notes:** Corresponding author: Hassan Ghaith. Data used in preparation of this article were obtained from the Alzheimer’s Disease Neuroimaging Initiative (ADNI) database (adni.loni.usc.edu). As such, the investigators within the ADNI contributed to the design and implementation of ADNI and/or provided data but did not participate in analysis or writing of this report. A complete listing of ADNI investigators can be found at: http://adni.loni.usc.edu/wp-content/uploads/how_to_apply/ADNI_Acknowledgement_List.pdf

**Keywords:** Threshold harmonization, Quantile mapping, Two cutoffs, P-tau217, Intermediate zone, Upper cutoff, Lower cutoff, Alzheimer’s disease, P-tau217 assays, P-tau217 platforms, Amyloid PET, ADNI

## Abstract

**Introduction:** Plasma p-tau217 accurately detects brain amyloid pathology, but differences in assay technology, calibration, and units prevent direct comparison of results. We evaluated whether a unified two-cutoff approach could be applied across five platforms.

**Methods:** In this retrospective, exploratory diagnostic accuracy study using Alzheimer’s Disease Neuroimaging Initiative data, plasma p-tau217 was compared with amyloid PET obtained within 365 days, using Fujirebio (n = 1,239), NULISA (n = 999), C2N (n = 721), Lilly (n = 125), and Janssen (n = 121). Values were quantile-mapped to the Fujirebio scale. Lower and upper cutoffs targeted mean sensitivity and specificity of at least 90%, respectively, and were internally validated using repeated five-fold cross-validation.

**Results:** Out-of-fold areas under the curve were 0.892–0.950. Unified cutoffs were 0.139 and 0.191 pg/mL (Fujirebio-equivalent), leaving 13.3%–14.1% of results intermediate. Sensitivity at the lower cutoff was approximately 89%– 91%, and specificity at the upper cutoff approximately 86%–98%. Compared with platform-specific cutoffs, sensitivity or specificity differed by up to 12.0 percentage points. Agreement between platforms in the same participants varied (weighted κ, 0.56–0.78). Older age and reduced kidney function lowered specificity on several platforms.

**Conclusions:** A common scale allowed shared cutoffs to be applied across platforms but did not make assays interchangeable. External prospective validation is required before clinical use.

## Introduction

Plasma p-tau217 is among the most accurate blood biomarkers for detecting brain amyloid pathology [1–3]. Its potential clinical role is to support the evaluation of Alzheimer’s disease by helping identify individuals likely to have positive amyloid PET results and directing those with indeterminate blood-test results toward confirmatory testing [1,2]. However, the clinical interpretation of plasma p-tau217 depends on the analytical platform used, as assays differ in technology, calibration, and units [3]. Consequently, values obtained using different platforms cannot be interpreted interchangeably.

Previous comparisons have demonstrated strong correlations between p-tau217 assays, alongside substantial analytical differences. A blinded comparison of 33 plasma p-tau assays found that candidate reference materials were not commutable across assays [4], while clinical comparisons identified proportional and systematic biases that limit interchangeability without platform-specific cutoffs [5]. Two-cutoff approaches, comprising rule-in and rule-out thresholds separated by an intermediate zone, have been proposed for individual assays [2,6–9]. Standardization frameworks have also been developed to rescale biomarker values [10,11]; however, these frameworks were not specifically designed to derive amyloid PET-anchored rule-in and rule-out cutoffs separated by an intermediate zone. Previous platform comparisons in ADNI and a Swedish mild cognitive impairment cohort [12,13] have not fully addressed whether cutoffs can be harmonized across additional platforms. Therefore, whether two p-tau217 cutoffs can be harmonized across platforms while preserving their ability to classify amyloid PET status remains uncertain.

To address these gaps, we conducted an exploratory study to characterize plasma p-tau217 platforms, assess whether their cutoffs could be expressed on a common scale, and quantify classification disagreement among five platforms. No formal hypotheses were prespecified.

## Methods

### Participants

Data used in the preparation of this article were obtained from the ADNI database (adni.loni.usc.edu) [14]. ADNI participants were recruited at sites in the United States and Canada. A total of 2,380 unique ADNI participants had a valid plasma p-tau217 result on at least one platform, and participants could contribute to more than one platform (Figure 1). After excluding those without usable amyloid PET within ±365 days, the primary analysis included 1,239 participants for Fujirebio (of 1,595 with valid results), 999 for NULISA (of 1,428), 721 for C2N %p-tau217 (of 917), 125 for Lilly (of 126) and 121 for Janssen (of 121). For C2N, 372 participants (51.6%) had p-tau217 concentrations below the limit of detection and were retained. For Lilly, 42 participants (33.6%) had values below the limit of quantification and were retained as left-censored observations. All eligible participants in the available ADNI files were included, without random sampling by the authors. No formal sample size calculation was performed. This report follows the Standards for Reporting of Diagnostic Accuracy (STARD) 2015 guideline [15].

**Figure 1.**
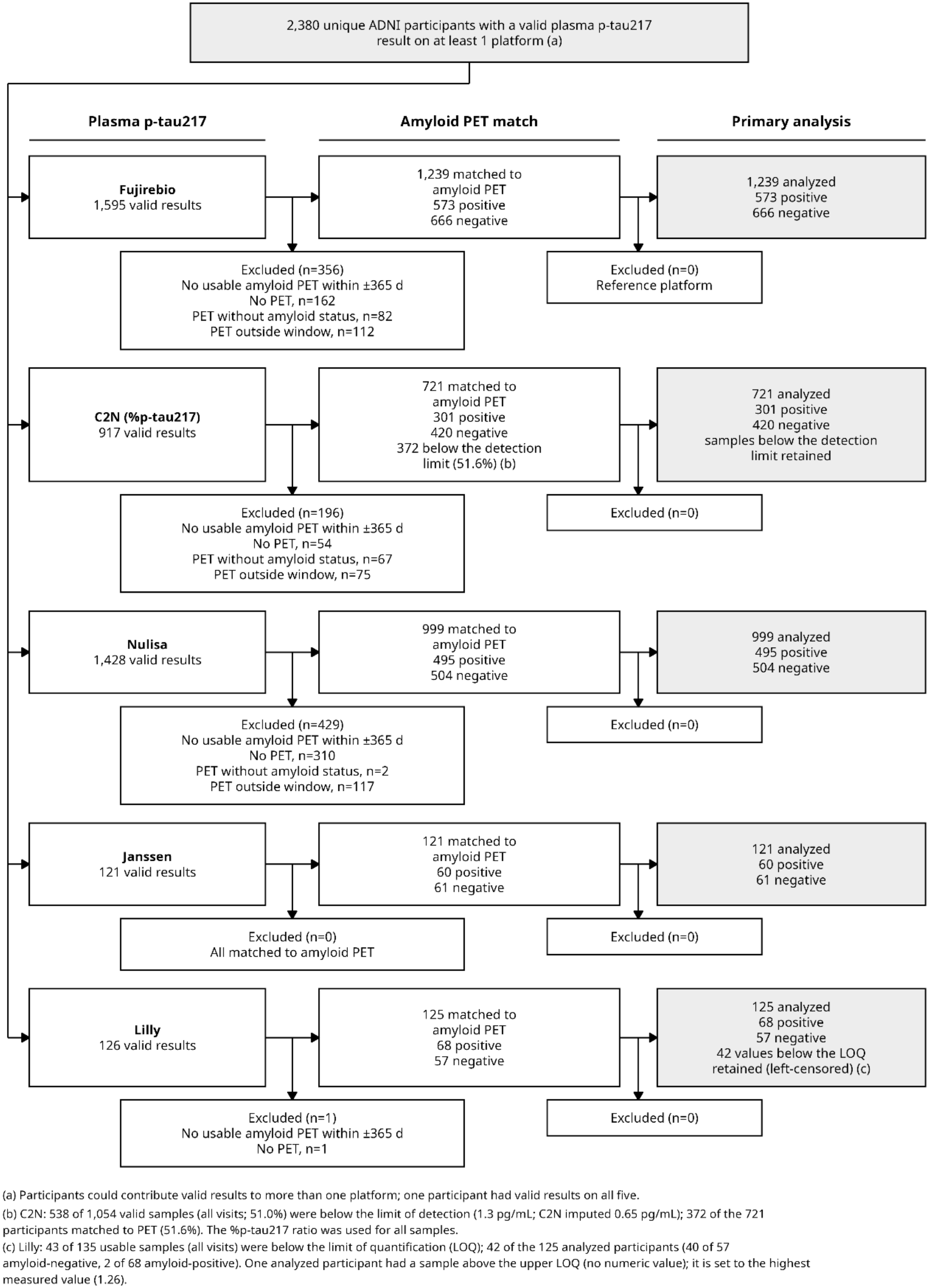
Participant flow by plasma p-tau217 platform (STARD flow diagram): valid results (any visit), matching to amyloid PET within ±365 days, and participants analyzed; numbers excluded and reasons are shown for each platform.

Demographic and clinical characteristics are presented in Table 1. Mean (SD) age ranged from 72.0 (7.2) to 78.0 (7.2) years, the proportion of female participants from 42% to 59%, and the proportion of APOE ε4 carriers from 40% to 49%. Mean BMI (27.2–27.6 kg/m²) and median eGFR, where available (75–77), were similar across platforms. Cognitively unimpaired individuals constituted the majority of the C2N (62%) and Fujirebio (55%) samples, whereas participants with mild cognitive impairment or dementia predominated in the NULISA (59%), Janssen (59%) and Lilly (61%) samples. The proportion of amyloid-β-positive participants ranged from 42% (C2N) to 54% (Lilly). The median interval between plasma collection and PET ranged from 6 to 12 days.

**Table 1.** Demographic and clinical characteristics of the participants analyzed.

| Platform | N | Age, mean (SD) | Female, % | APOE ε4 carrier, % | BMI, mean (SD) | eGFR, median (n) | CN / MCI / dementia, % | Amyloid+, % | Days plasma–PET, median (IQR) |
|---|---|---|---|---|---|---|---|---|---|
| Fujirebio | 1239 | 73.5 (8.5) | 54 | 42 | 27.3 (5.7) | 77 (1050) | 55/32/13 | 46 | 9 (1-36) |
| C2N (all samples) | 721 | 73.1 (8.4) | 59 | 40 | 27.6 (6.0) | 77 (720) | 62/30/8 | 42 | 12 (1-35) |
| Nulisa | 999 | 72.0 (7.2) | 51 | 44 | 27.3 (5.0) | 75 (923) | 41/47/12 | 50 | 7 (1-19) |
| Janssen | 121 | 78.0 (7.2) | 42 | 40 | 27.6 (6.0) | NA | 41/44/15 | 50 | 6 (1-15) |
| Lilly | 125 | 74.1 (7.7) | 52 | 49 | 27.2 (5.9) | 75 (59) | 39/45/16 | 54 | 7 (2-34) |

CN = cognitively normal; MCI = mild cognitive impairment; SD = standard deviation; IQR = interquartile range; BMI = body mass index; eGFR = estimated glomerular filtration rate; APOE = apolipoprotein E; PET = positron emission tomography; Amyloid+ = amyloid-positive on PET. Percentages for clinical diagnosis and APOE ε4 carriage are calculated among participants with available data: diagnosis, Fujirebio n = 1,236, C2N n = 718 and Lilly n = 123 (the other participants had no diagnosis within 365 days of the plasma draw); APOE ε4, Fujirebio n = 1,189 and C2N n = 674.

### PET acquisition and analysis

Amyloid PET scans were acquired between May 2010 and February 2026. Two amyloid PET tracers were used: [¹⁸F]florbetapir, acquired 50–70 minutes after injection of 10 mCi (370 MBq), and [¹⁸F]florbetaben, acquired 90–110 minutes after injection of 8.1 mCi (295 MBq). The distribution of [¹⁸F]florbetapir and [¹⁸F]florbetaben scans across platforms is presented in eFigure 3.

**Figure 2.**
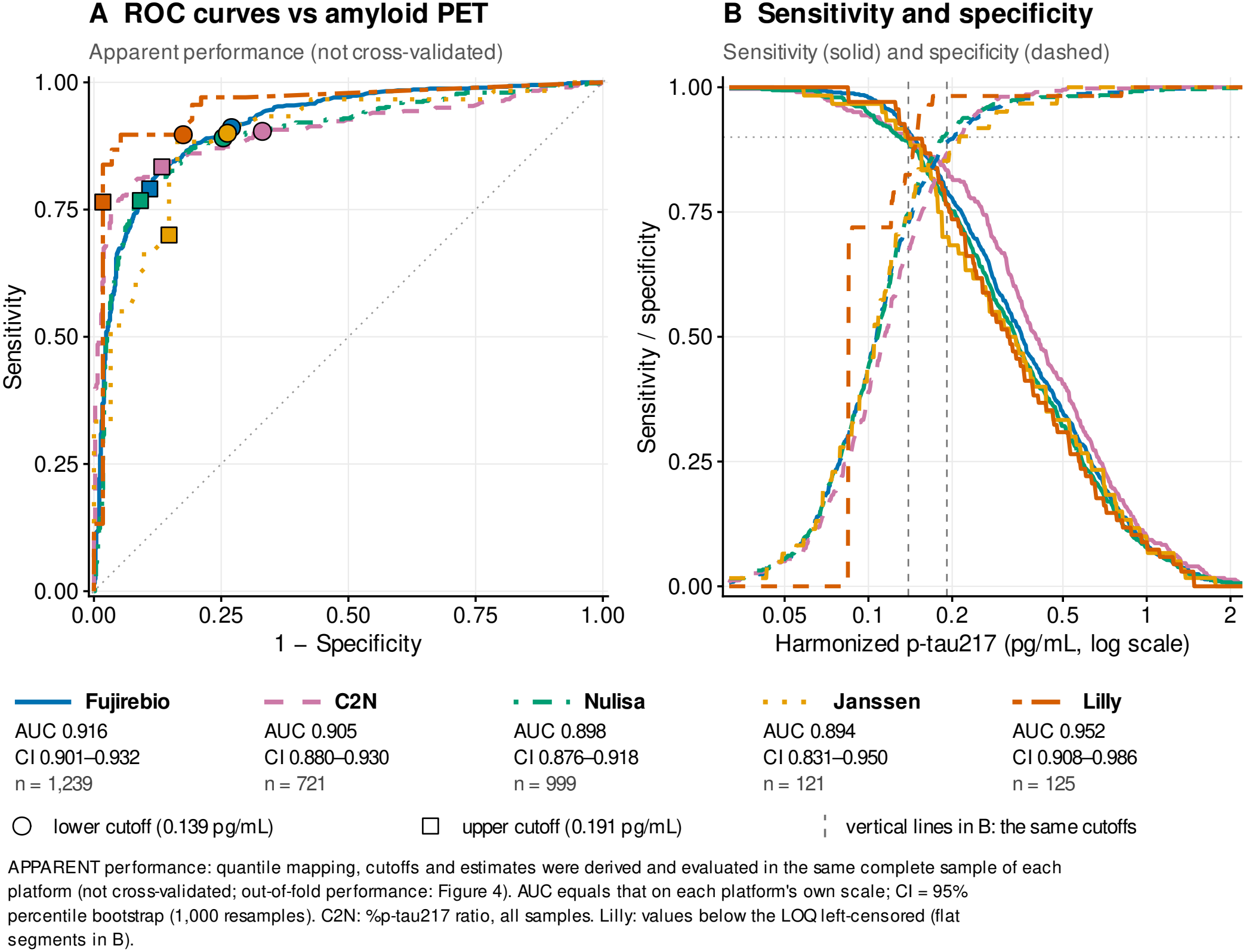
Apparent diagnostic performance of harmonized plasma p-tau217 against amyloid PET. (A) ROC curves on the harmonized (quantile-mapped, Fujirebio-equivalent) scale; circles and squares mark the lower (0.139 pg/mL) and upper (0.191 pg/mL) unified cutoffs. AUC (95% CI; percentile bootstrap, 1,000 resamples) is given for each platform. (B) Sensitivity (solid) and specificity (dashed) across the harmonized scale; dashed vertical lines show the unified cutoffs. The quantile mapping, the cutoffs and all estimates shown were derived and evaluated in the same complete sample of each platform (apparent performance, not cross-validated); out-of-fold performance is reported in Figure 4. C2N uses the %p-tau217 ratio of all samples, including those below the assay detection limit; Lilly values below the limit of quantification are treated as left-censored.

**Figure 3.**
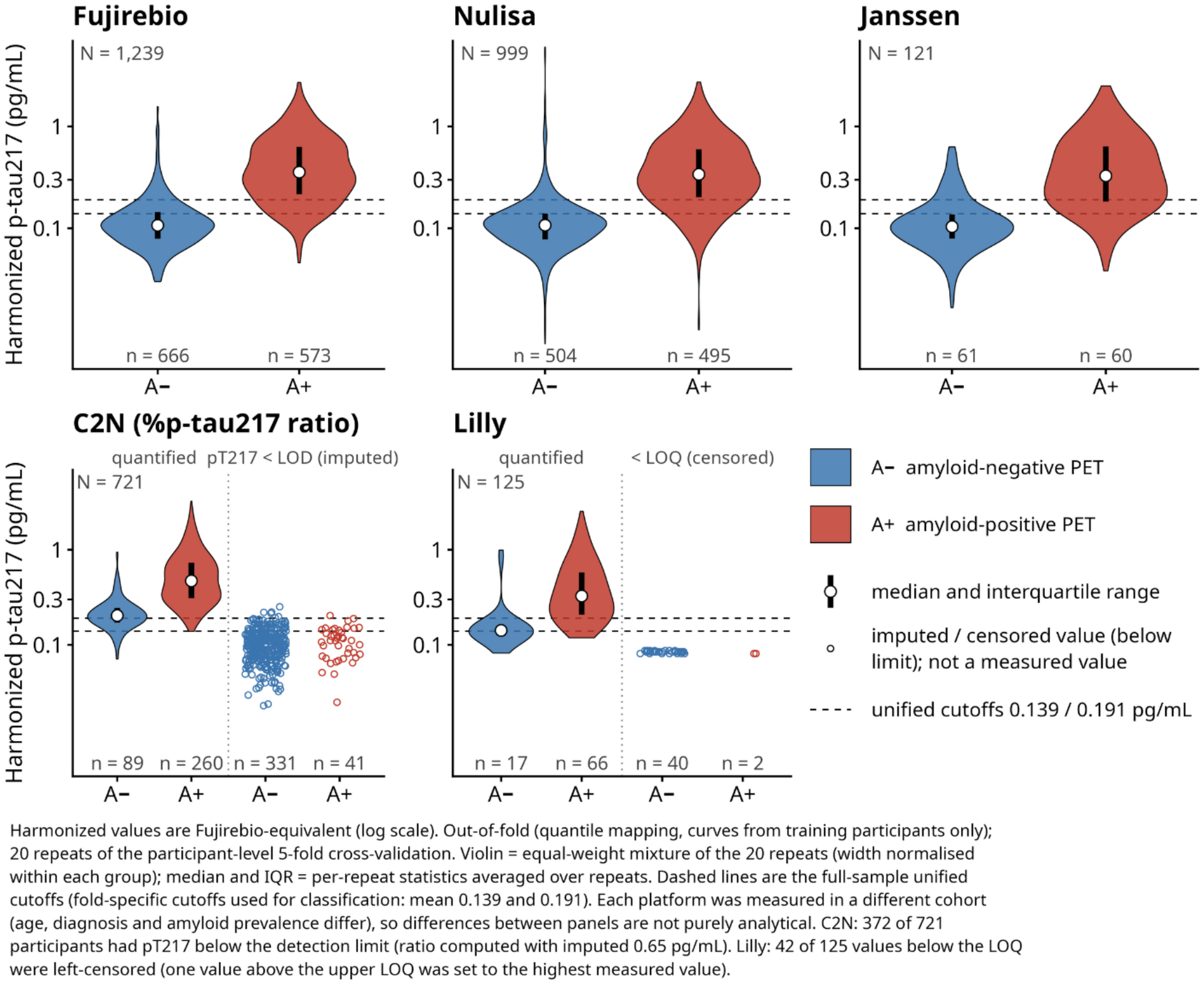
Harmonized plasma p-tau217 by amyloid PET status and platform. Distribution of out-of-fold harmonized p-tau217 (Fujirebio-equivalent, pg/mL, log scale) in amyloid-negative (A−) and amyloid-positive (A+) participants. Violins show the equal-weight mixture of the 20 cross-validation repeats; the white dot and bar are the median and interquartile range (computed within each repeat and averaged). Dashed lines: unified cutoffs 0.139 and 0.191 pg/mL. For C2N, participants with pT217 below the detection limit (372/721; imputed value) and, for Lilly, participants below the limit of quantification (42/125; left-censored) are shown separately as hollow points and are not part of the violins. Platforms were measured in different cohorts, so differences between panels do not isolate analytical differences.

Amyloid positivity was determined using tracer-specific thresholds applied to cortical summary standardized uptake value ratios (SUVRs) normalized to the whole cerebellum [16]. Amyloid status was generated by the UC Berkeley automated PET-processing pipeline independently of plasma biomarker results. Among amyloid-positive participants, median amyloid burden ranged from 67 to 77 Centiloids across platforms (eFigure 3).

### Plasma biomarker collection and analysis

Plasma samples were collected between July 2010 and March 2026 in two 10-mL lavender-top EDTA tubes. Tubes were gently inverted 10–12 times immediately after collection and centrifuged at room temperature within 1 hour of collection for 15 minutes at 3,000 rpm (approximately 1,500 × g) using a swinging-bucket rotor with the brake on. Plasma was subsequently transferred into 13-mL plastic transfer tubes with lavender screw caps. Long-term biofluid storage was maintained at −80°C across all testing cores. Baseline biofluid processing procedures were standardized across all ADNI phases. Cutoffs on the harmonized scale are expressed in pg/mL (Fujirebio-equivalent). The Fujirebio [2], Lilly [8], C2N [9], Nulisa [17] and Janssen [18] assays have been described previously.

### Statistical analysis

Analyses were conducted using R version 4.6.2 (conditional quantile regressions with the package quantreg, version 6.1). Cutoffs and the unified scale were derived post hoc from the data, and subgroup analyses were considered exploratory. Participants with missing values for a given variable were excluded from the analysis.

ROC curves and AUCs were calculated on each platform’s original scale, with 95% confidence intervals (CIs) estimated using 1,000 bootstrap resamples. Out-of-fold AUCs that are calculated using fold-specific mappings were pooled across folds and averaged over the 20 repeats. 95% CIs for out-of-fold sensitivity, specificity, intermediate-zone proportion and accuracy were estimated using 1,000 participant-level bootstrap resamples. Pairwise AUC differences between platforms in the same participants were tested with the DeLong method [19], and agreement between platforms was quantified with linearly weighted Cohen’s κ [20].

Each platform’s values were mapped to the Fujirebio scale using quantile mapping without covariates. Values were log10-transformed, except NULISA NPQ values, which are already on a log2 scale and were used as reported. Quantiles were estimated separately for each platform at 49 levels (0.02–0.98) using intercept-only quantile regression [21]. Each value was then replaced with the corresponding Fujirebio value at the same quantile level (eMethods 2). This mapping is monotonic, does not use covariates, and does not incorporate information on amyloid status. For C2N, the %p-tau217 ratio from all samples was used, whereas for Lilly and the C2N concentration analysis, values at or below the limit were treated as left-censored.

To establish unified cutoffs on the Fujirebio-equivalent scale, the lower cutoff was defined as the largest value at which the mean sensitivity across the five platforms was ≥90%. The upper cutoff was defined as the smallest value at which the mean specificity was ≥90%. Participants were subsequently classified into three zones: (1) low, below the lower cutoff; (2) intermediate, between the two cutoffs; and (3) high, at or above the upper cutoff.

Internal validation was performed using repeated 5-fold cross-validation, repeated 20 times and stratified at the participant level. Within each split, the quantile curves and two unified cutoffs were derived using training participants only. This follows the principle that every step of model fitting must be repeated within each cross-validation loop for the error estimate to be unbiased. [22] Test participants were then transformed and classified using these training-derived parameters. Each participant was assigned to a single fold, which was kept consistent across all platforms; fold assignments were generated in R with a fixed random seed and stratified by amyloid status and by membership in the two smallest cohorts (Janssen and Lilly). Out-of-fold results were pooled within each repeat and averaged across the 20 repeats.

Sensitivity analyses included restricting the plasma–PET interval to ≤90 or ≤180 days; deriving unified cutoffs with platforms weighted by sample size or using only Fujirebio, C2N, and Nulisa; and excluding PET scans that had not undergone quality checks by the PET core. For comparison, alternative mappings conditional on age and sex, or on age, sex, and diagnosis, were also performed (quantile regression with these covariates), which required complete data for these variables on the platforms being mapped (the Fujirebio reference scale was not restricted). All sensitivity analyses used the same cross-validation design as the primary analysis (20 repeats of 5-fold cross-validation). Agreement between platforms under the three mapping specifications is presented in eFigure 2.

Exploratory covariate analyses (logistic and linear regression, and stratification) are described in eMethods 1.

## Results

### Demographics

A total of 2,380 unique ADNI participants had at least one valid plasma p-tau217 result across the five platforms. Following matching with amyloid PET scans, 1,239 participants were included in the Fujirebio platform, 573 were amyloid-positive and 666 were amyloid-negative. 721 participants in C2N with 301 positive and 420 negative. 999 participants in Nulisa with 495 positive and 504 negative, 121 in Janssen with 60 positive and 61 negative, and 125 in Lilly with 68 positive and 57 negative. All matched participants were retained in the primary analysis, with no additional exclusions. Similarly, 42 Lilly participants had values below the limit of quantification (LOQ) and were retained as left-censored observations. Before PET matching, exclusions were primarily due to the absence of usable amyloid PET scans within the specified time window, missing amyloid status, or PET scans outside the ±365-day window (Figure 1).

AUCs were similar across the platforms (0.894–0.952 on each platform’s own scale, which equals the harmonized-scale AUC because the mapping is monotone; Figure 2), and out-of-fold AUCs were 0.892–0.950 (Figure 4).

**Figure 4.**
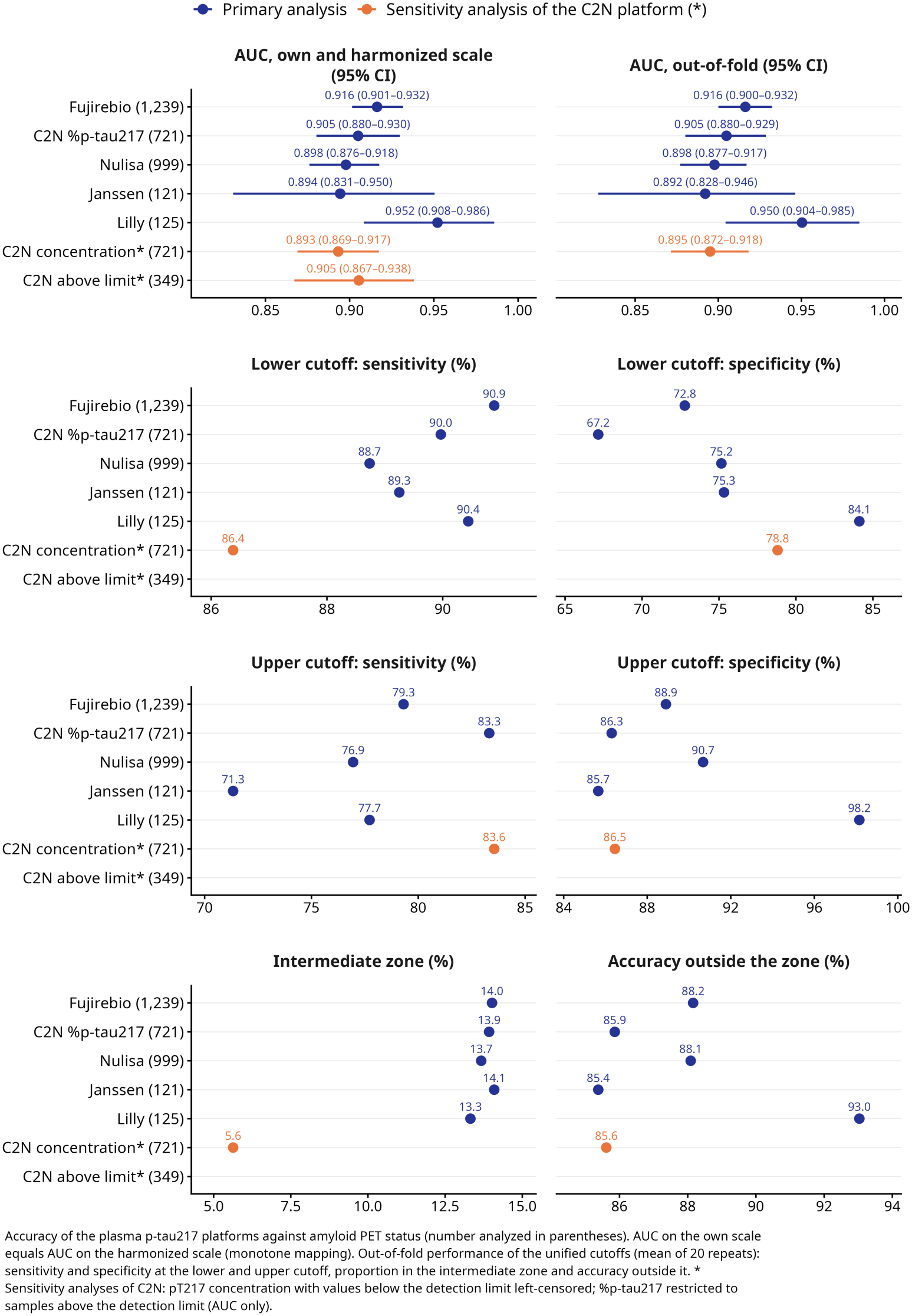
Diagnostic accuracy of the plasma p-tau217 platforms against amyloid PET, and out-of-fold performance of the unified cutoffs.

### Unified cutoffs

Unified cutoffs on the Fujirebio-equivalent scale were 0.139 pg/mL (lower) and 0.191 pg/mL (upper); cross-validated values were 0.139 ± 0.004 and 0.191 ± 0.006 pg/mL (mean ± SD across folds; the distributions of harmonized values by amyloid status are shown in Figure 3). Because the mapping is monotone and does not depend on covariates, the cutoffs correspond to fixed values on each platform’s own scale (Figure 7): Nulisa NPQ 10.98 and 11.41; C2N %p-tau217 1.73% and 2.54%; Janssen 0.048 and 0.071; Lilly 0.153 and 0.241 U/mL.

Compared with platform-specific cutoffs derived in all participants on each platform’s own scale, out-of-fold sensitivity or specificity with the unified cutoffs differed by up to 2.3 points for Fujirebio, 3.9 for C2N, 4.9 for Nulisa, 4.7 for Janssen and 12.0 for Lilly; the difference was clearly largest in Lilly, the smallest cohort. When platform-specific cutoffs were instead derived in the training folds (eFigure 7), their intermediate zone was smaller than with the unified cutoffs only in Lilly (2.7% vs 13.3%) and larger in the other four platforms (14.2–21.8% vs 13.7–14.1%). The out-of-fold distribution of participants across the three zones is shown in eFigure 1. Their distribution by amyloid PET status is shown in eFigure 5. The precision of the out-of-fold performance estimates is shown in eFigure 6.

**Figure 5.**
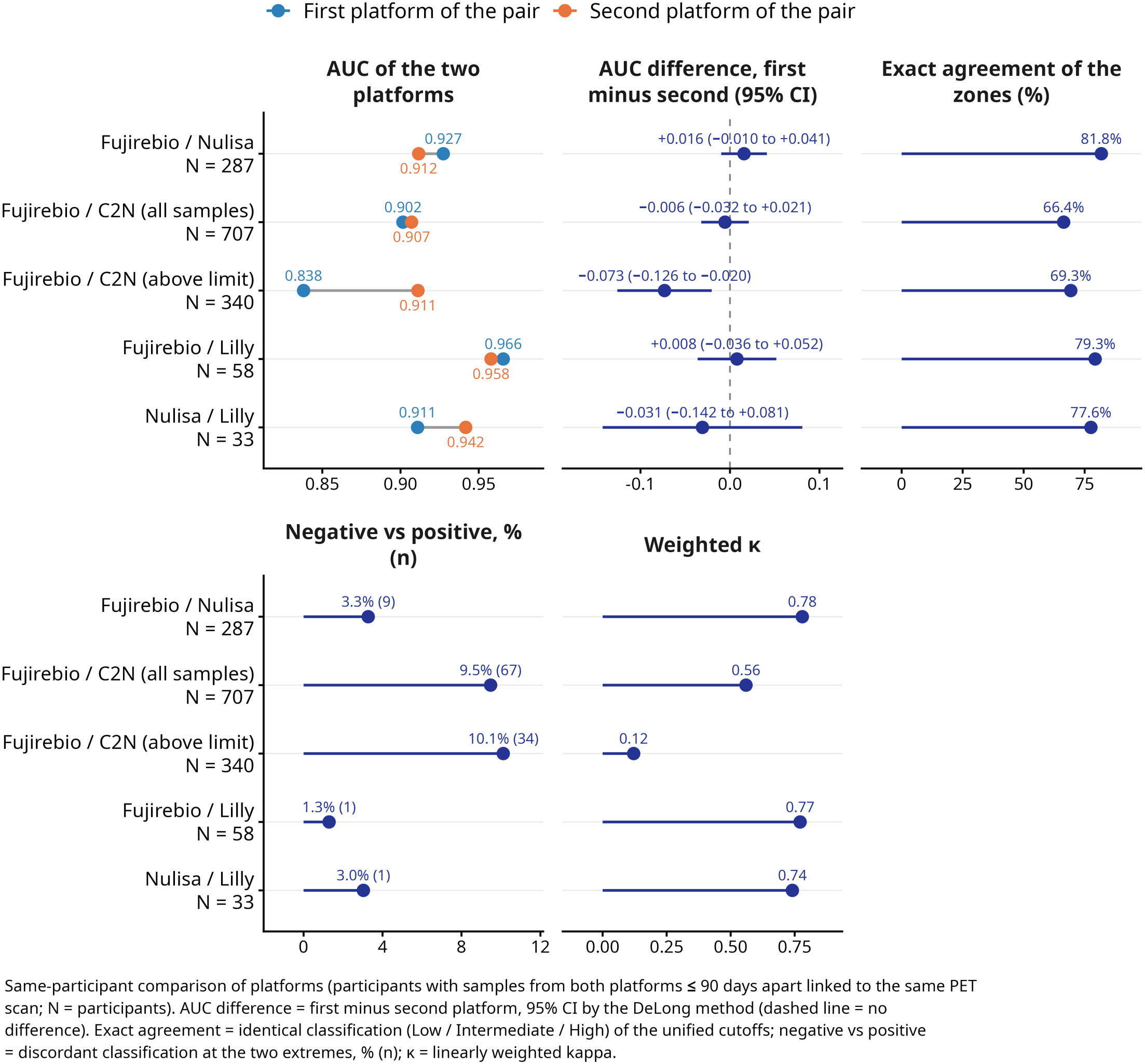
Same-participant comparison of platforms: accuracy and reclassification. AUC = area under the curve (first / second platform of each pair); AUC difference = first minus second platform, with 95% CI (DeLong method); exact agreement = identical classification (negative / intermediate / positive); negative vs positive = discordant classification at the two extremes, % (n); κ = linearly weighted kappa. N = participants with samples from both platforms ≤ 90 days apart linked to the same PET scan. Values are out-of-fold (harmonized values from the quantile curves derived in the training participants; cutoffs of the fold that held the participant out).

**Figure 6.**
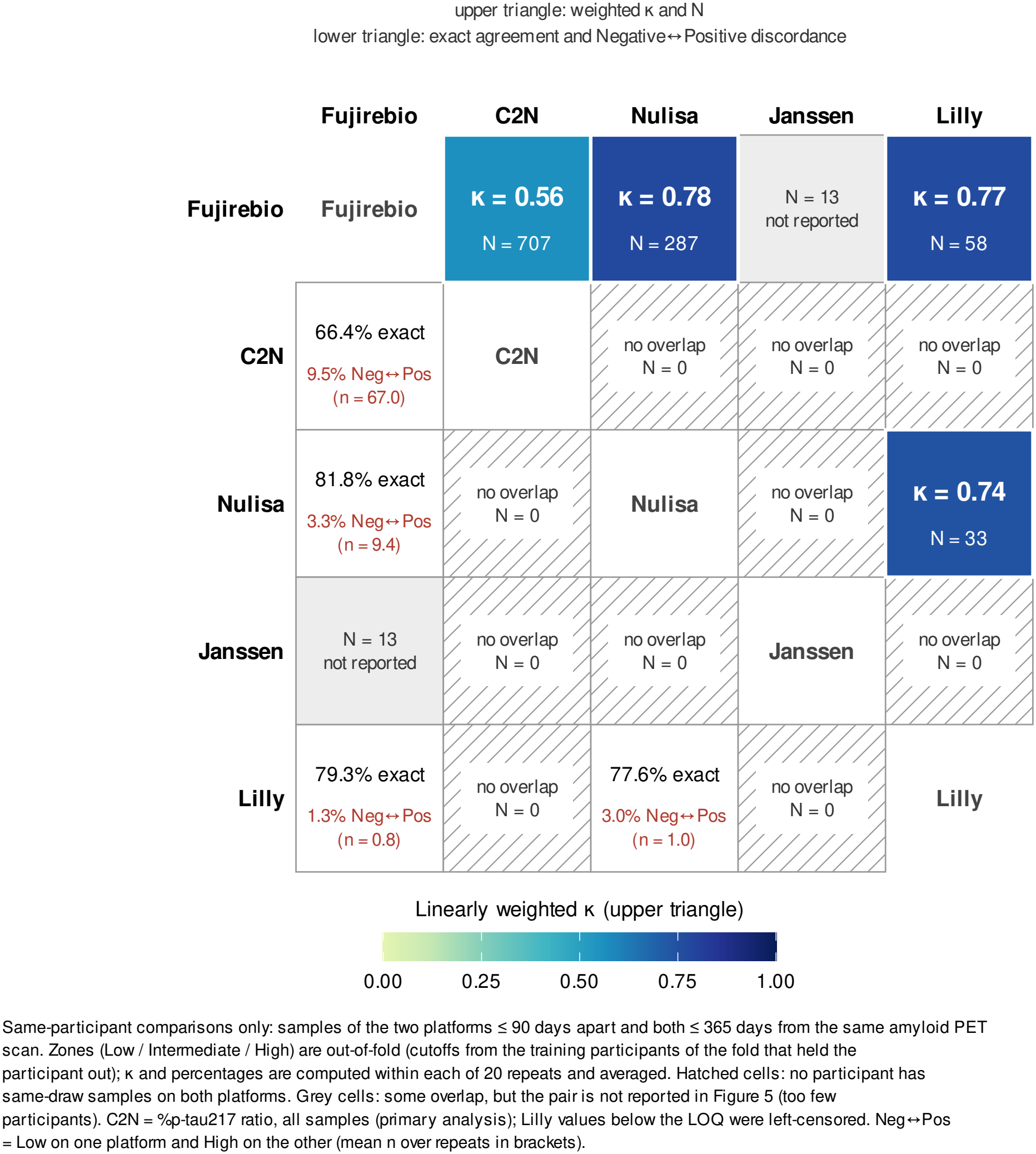
Pairwise agreement of unified-cutoff classifications between platforms in the same participants. Linearly weighted Cohen’s κ (upper triangle, with number of participants) and exact agreement and Negative-versus-Positive discordance (lower triangle) for participants with samples from both platforms ≤ 90 days apart and ≤ 365 days from the same amyloid PET scan (values correspond to Figure 5). Zones are out-of-fold and statistics are averaged over 20 repeats. Hatched cells: no participant with samples from both platforms. Grey cells: overlap present (N = 13) but not reported. C2N: %p-tau217 ratio, all samples.

**Figure 7.**
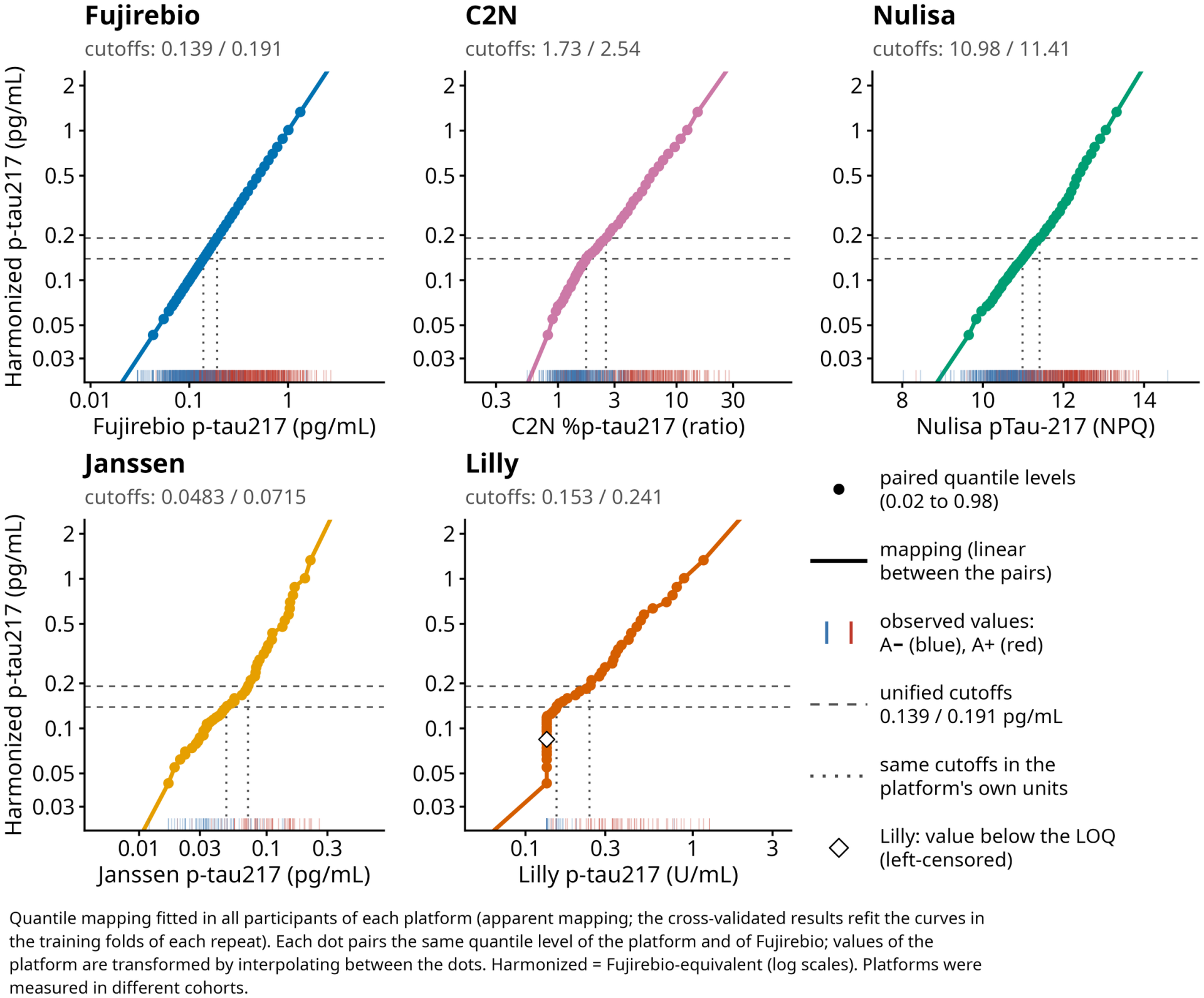
Quantile mapping of each platform to the Fujirebio-equivalent scale. Each dot pairs the same quantile level (0.02, 0.04, …, 0.98) of the platform with that of Fujirebio; the line is the mapping (straight between the pairs, extended beyond the outer levels). Horizontal dashed lines: unified cutoffs 0.139 and 0.191 pg/mL (Fujirebio-equivalent); dotted vertical lines: the same cutoffs in each platform’s own units (C2N %p-tau217 1.73% and 2.54%; Nulisa NPQ 10.98 and 11.41; Janssen 0.048 and 0.071; Lilly 0.153 and 0.241 U/mL). Rug marks: observed values in amyloid-negative (blue) and amyloid-positive (red) participants. Lilly: values below the limit of quantification are left-censored and mapped through half the quantile level of the limit (diamond). The mapping was fitted in all participants of each platform (apparent mapping); the cross-validated results refit the curves in the training folds of each repeat. Platforms were measured in different cohorts.

### Comparison and Classification

Fujirebio and Nulisa had similar accuracy (Figure 5; AUC difference +0.016; 95% CI −0.010 to +0.041). Fujirebio and C2N had similar AUCs (difference −0.006; 95% CI −0.032 to +0.021). Fujirebio and Janssen shared only 13 participants with same-draw samples, and C2N had no same-draw overlap with Nulisa, Janssen or Lilly. Conditioning the mapping improved the agreement for Fujirebio–C2N (κ 0.56 without covariates, 0.60 with age and sex, 0.63 with age, sex and diagnosis), but changed it little for Fujirebio–Nulisa (κ 0.78–0.79); the two Lilly pairs (n = 58 and 33) changed by up to 0.07 in κ without a consistent pattern (exact agreement for all pairs under the three specifications is shown in eFigure 2).

### Performance by clinical diagnosis

Diagnosis. Amyloid positivity rose with clinical stage (Fujirebio 31.7% in cognitively normal participants, 55.2% in MCI, 86.0% in dementia), and performance of the unified cutoffs depended on stage (Figure 8).

**Figure 8.**
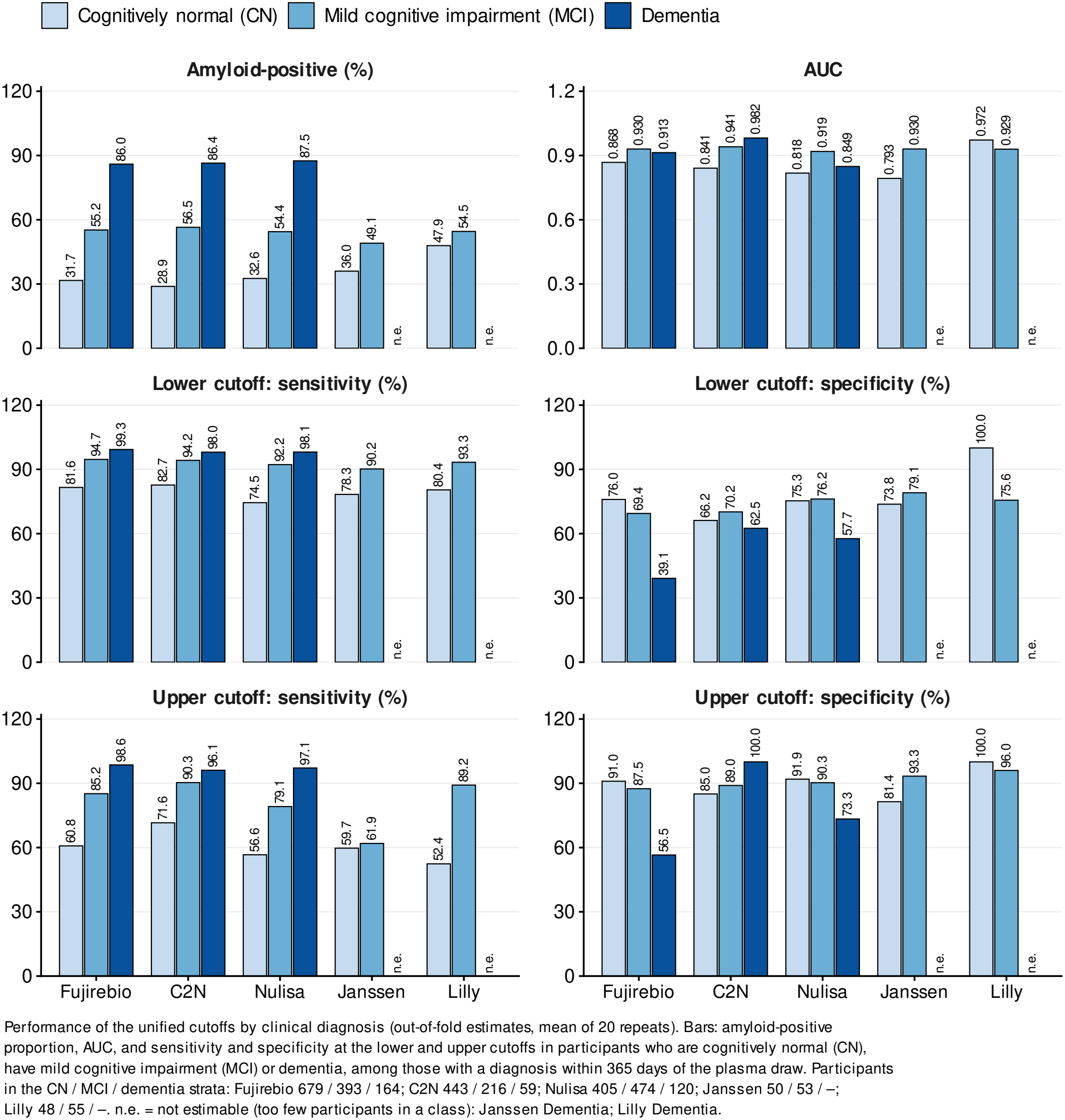
Performance of the unified cutoffs by clinical diagnosis. CN = cognitively normal; MCI = mild cognitive impairment; AUC = area under the curve; sens = sensitivity; spec = specificity; Amyloid+ = amyloid-positive on PET. Not estimable = too few participants in a class. Values are out-of-fold estimates (mean of 20 repeats). The strata include participants with a diagnosis within 365 days of the plasma draw (Fujirebio 1,236 of 1,239, C2N 718 of 721 and Lilly 123 of 125).

In cognitively normal participants AUC was lower than in MCI in four platforms (not in Lilly, n = 48) and sensitivity at the upper cutoff was low (Fujirebio 60.8%, Nulisa 56.6%, Lilly 52.4%), whereas specificity in dementia was low because few amyloid-negative participants remained (in Fujirebio, 23 of 164 participants with dementia, 14%; specificity 39.1% at the lower and 56.5% at the upper cutoff). The C2N dementia stratum rests on 8 amyloid-negative participants. The Janssen and Lilly dementia strata had too few participants in a class to estimate.

### Sensitivity Analyses

Restricting the plasma–PET interval to 90 or 180 days, weighting the platforms by sample size, deriving the cutoffs from the three larger platforms only, or excluding PET scans without a quality-control pass gave unified cutoffs of 0.134–0.140 pg/mL (lower) and 0.180–0.201 pg/mL (upper), compared with 0.139 and 0.191 pg/mL in the primary analysis (eFigure 4). Out-of-fold AUC changed by 0.004 or less in Fujirebio, C2N and Nulisa, and Lilly remained the platform with the largest difference from its platform-specific cutoffs (12–15 points). Mapping conditional on age and sex, or on age, sex and diagnosis, gave unified cutoffs of 0.142 and 0.195, or 0.145 and 0.214 pg/mL, respectively; the upper cutoff was therefore the cutoff most sensitive to the mapping specification, and agreement between platforms under the three specifications is shown in eFigure 2.

In an exploratory sensitivity analysis in which the quantile mapping was built only from participants with both platforms measured, the full-sample unified cutoffs (mean of three platforms) were 0.136 and 0.196 pg/mL, compared with 0.140 and 0.201 pg/mL for the primary mapping applied to the same three platforms (eFigure 4). Fujirebio sensitivity at the lower cutoff and specificity at the upper cutoff were similar (91.6% and 89.2% vs 90.9% and 89.8%), as was the exact agreement between platforms in the same participants (Fujirebio/Nulisa 81.2% vs 81.9%; Fujirebio/C2N 66.9% vs 65.6%; eFigure 2). The largest difference from platform specific cutoffs across the three platforms was 3.6 percentage points (Fujirebio) vs 4.6 (Nulisa) with the primary mapping (eFigure 4).

### Covariates and their effect on the cutoffs

The analyses below use out-of-fold harmonized values and the unified cutoffs, which were not re-derived or adjusted within strata. Because the mapping uses no covariate, covariate effects on the harmonized value are those of each platform’s own measurement.

Association with amyloid status. Adjusting for age, sex, ε4 and BMI changed the plasma association little (for example, odds ratio per SD of the harmonized value in Fujirebio 13.7 [95% CI 10.2–18.4] unadjusted vs 12.0 [8.7–16.4] adjusted) and raised AUC slightly (Fujirebio +0.018, 95% CI 0.011–0.027; C2N +0.028, 0.015–0.045; Nulisa +0.020, 0.013–0.031; Janssen +0.008, −0.001 to 0.046; Lilly +0.012, 0.000 to 0.038).

Age. Age lowered specificity at the lower cutoff in four of the five platforms: at age ≥ 75 years it fell by 23 points in Fujirebio (80.6% to 57.3%), 17 in Nulisa, 14 in Janssen and 6 in Lilly, but not in C2N (67.3% vs 66.8%), with higher sensitivity in four of five platforms. Age was not the largest effect in every platform: reduced kidney function (Fujirebio), sex (Nulisa and Lilly) and BMI (Janssen) shifted specificity by similar or larger amounts (eFigure 8). Among amyloid-negative participants the harmonized value rose with age (Fujirebio +0.23 SD per SD of age, 95% CI 0.15 to 0.31; Nulisa +0.18, 0.08 to 0.27), so the fixed cutoffs behave more liberally in older adults; this age dependence belongs to the measurement and is not removed by the mapping. C2N (+0.07 SD per SD of age; 95% CI −0.04 to 0.17) and Lilly (+0.26; −0.25 to 0.77) were estimated but are not interpreted because most of their amyloid-negative values are at or below the detection or quantification limit, and the Janssen estimate was imprecise (+0.13 SD per SD of age; 95% CI −0.18 to 0.43; n = 60).

Kidney function. At eGFR < 60, specificity at the lower cutoff fell from 78.9% to 49.3% (Fujirebio), 69.0% to 58.3% (C2N) and 76.2% to 68.4% (Nulisa); at the upper cutoff it also fell in Fujirebio (93.3% to 72.1%). In amyloid-negative participants, the harmonized value fell with higher eGFR in Fujirebio (−0.27 SD per SD, 95% CI −0.35 to −0.19) and NULISA (−0.11, −0.21 to −0.02). The C2N (+0.12, 0.02 to 0.22) and Lilly (+0.07, −0.55 to 0.70) estimates were not interpreted for the same reason. The unified cutoffs are therefore not adequate for reduced kidney function in Fujirebio and, to a lesser degree, in C2N and Nulisa. Janssen had no creatinine within 365 days of the draw and the Lilly stratum was not estimable, so the kidney effect is established for three of five platforms.

## Discussion

Our study revealed a number of important findings. First, all plasma p-tau217 platforms demonstrated high discrimination of amyloid PET status, as quantile mapping enabled a common pair of cutoffs (0.139 and 0.191 pg/mL, Fujirebio-equivalent) to be expressed in each platform’s own units. Specifically, we observed that out-of-fold sensitivity at the lower cutoff was approximately 90%, while specificity at the upper cutoff ranged from approximately 86% to 98%, with Intermediate results being accounted for 13.3%–14.1% of participants. However, a common scale did not make platforms interchangeable, as individual classifications differed between assays, particularly between Fujirebio and C2N. Furthermore, the unified cutoffs did not perform uniformly across clinical stage, age, or kidney function.

Our study has several important limitations. First, quantile mapping aligns distributions rather than providing analytical calibration. Because platforms were measured in partly different participants, with differences in diagnostic composition and amyloid prevalence, some cohort differences may have been absorbed into the mapping. Second, the cutoffs were derived post hoc and validated only internally, requiring external validation before any clinical application. Third, pairing plasma measurements with PET scans obtained up to 365 days apart may have introduced misclassification, although restricting this interval did not materially change the derived cutoffs. Fourth, the Janssen and Lilly cohorts were relatively small, which may have reduced the precision of the estimates. Additionally, several covariate strata yielded imprecise estimates, and same-participant comparisons were limited or unavailable for several platform pairs. Fifth, many C2N and Lilly measurements were below their respective detection or quantification limits, requiring imputation or censoring. Finally, ADNI represents a selected research cohort, and our findings may not generalize to primary care settings, more diverse populations, or individuals with substantial comorbidity.

Several limitations also arise from the existing literature. These include standardized assays and agreed-upon cutoffs remain lacking [23–30]. Candidate reference materials have not demonstrated commutability across assays [4], while immunoassays show systematic and proportional bias [5]. A meta-analysis involving cognitively impaired individuals found considerable variation in single-cutoff accuracy across tests, with most included studies at high risk of bias [31]. Head-to-head studies have also differed in their platforms, populations, and reference standards [3,12,13,32,33], while many proposed dual cutoffs remain specific to individual assays or cohorts [34,35]. These limitations make it difficult to establish universally applicable thresholds and interpret results consistently across platforms.

Notwithstanding these limitations, our study has several key strengths. These include its evaluation of a common-scale, two-cutoff approach across five plasma p-tau217 platforms against amyloid PET. Previous studies have compared platforms [3,12,13] or evaluated harmonization methods [10,11,36]. We extend this evidence by repeating both the mapping and cutoff derivation within cross-validation, comparing unified with platform-specific cutoffs, and quantifying classification disagreement among individuals measured using different platforms. Importantly, the mapping procedure did not use amyloid status or covariates, and the derived cutoffs remained broadly stable across most sensitivity analyses.

Our findings are broadly consistent with previous evidence demonstrating high diagnostic performance of mass spectrometry and several immunoassays for plasma p-tau217 [3,37,38]. They also agree with reports showing that platforms differ in diagnostic accuracy, intermediate-result proportions, and agreement [31–33]. Thus, similar AUCs should not be interpreted as evidence that different assays classify the same individual identically.

The use of two cutoffs is consistent with previous studies and reviews demonstrating that an intermediate zone can improve diagnostic accuracy or reduce misclassification, but also increases the proportion of indeterminate results [7,34,35,39–44]. The intermediate-result proportions observed in our study (13.3%–14.1%) were below the maximum of 15%–20% recommended by the Global CEO Initiative on Alzheimer’s Disease [45]. However, a relatively small intermediate zone is not sufficient by itself to establish clinical suitability. Sensitivity and specificity did not reach 90% at the relevant cutoff on every platform, which is important when considering published performance standards for triage and confirmatory testing [45,46]. Furthermore, lower performance in certain disease stages supports interpreting biomarker results in the context of pretest probability and considering confirmatory testing when necessary [46,47].

Quantile mapping has previously demonstrated good performance in reducing assay-related effects in plasma p-tau217 measurements [36]. Our findings further suggest that a shared scale can facilitate the use of common reporting thresholds across platforms, although this approach involves trade-offs. Platform-specific cutoffs produced a smaller intermediate zone only in Lilly, while the largest reduction in performance associated with unified cutoffs occurred with Lilly. Therefore, although unified cutoffs may facilitate comparisons across studies, they cannot replace assay-specific validation.

Importantly, harmonization did not eliminate biological influences on biomarker measurements. The reduction in specificity among older individuals is consistent with reports of age-related increases in p-tau217 concentrations among amyloid-negative individuals [48]. Sex and body mass index have also been reported to influence biomarker concentrations or classification [49,50]. Similarly, lower specificity in individuals with reduced kidney function agrees with studies associating kidney disease with higher biomarker concentrations and supporting the use of adapted thresholds [51,52]. However, other studies have reported limited clinical effects of kidney function, particularly in cases of mild impairment or when ratio-based measurements are used [53–55]. Differences in study populations, assay technologies, and the degree of kidney impairment may partly explain these inconsistencies.

Our findings highlight several important directions for future research. First, the proposed mapping approach and unified cutoffs should be prospectively evaluated in independent and diverse populations, including primary care and memory clinic settings. Second, future head-to-head studies should measure all platforms in the same participants to distinguish analytical differences from cohort-related variation. Third, commutable reference materials are needed to enable direct comparisons between statistical harmonization and true analytical calibration. Fourth, further studies should investigate whether adjusted or subgroup-specific cutoffs improve classification among older adults and individuals with kidney disease.

## Conclusions

Plasma p-tau217 discriminated amyloid PET status well on all five platforms, and quantile mapping allowed one pair of cutoffs to be expressed in each platform’s own units. However, a common scale did not make the assays interchangeable, because individual classifications differed between platforms, and performance varied with clinical stage, age, and kidney function. These unified cutoffs may help compare results across research studies, but they are not ready for clinical decision-making. They require external, prospective validation, ideally with all platforms measured in the same participants, alongside further work toward true analytical standardization.

## Supporting information

STARD 2015 Checklist

## Declarations

### Author contributions

All authors (HG and AN) had full access to all of the data in the study and take responsibility for the integrity of the data and the accuracy of the data analysis. HG is the first and corresponding author. Concept and design: HG and AN; Interpretation of data: HG; Statistical analysis: HG; Drafting of the manuscript: AN and HG; Critical review of the manuscript for important intellectual content: AN and HG.

## Registration and protocol

This retrospective analysis was not registered, and no written protocol or pre-specified analysis plan exists.

## Ethics

This analysis used de-identified data from ADNI, which was approved by the institutional review boards of all participating sites; written informed consent was obtained from all participants or their authorized representatives.

## Data Availability

ADNI data are available to qualified researchers on application at adni.loni.usc.edu. Participant-level data can be obtained only through the ADNI/LONI Image and Data Archive after approval of a data use application, and under the ADNI Data Use Agreement the authors cannot redistribute them. Derived participant-level datasets (including the harmonized p-tau217 values) will not be shared by the authors; they may be made available only through ADNI-LONI or another NIA-designated repository, as determined by the ADNI study PI. Summary results supporting the findings are reported in the article. The R code is available at https://github.com/Hassanghaith/adni-ptau217-harmonization

https://adni.loni.usc.edu/

https://github.com/Hassanghaith/adni-ptau217-harmonization

## Acknowledgments

Data used in preparation of this article were obtained from the Alzheimer’s Disease Neuroimaging Initiative (ADNI) database (adni.loni.usc.edu). As such, the investigators within the ADNI contributed to the design and implementation of ADNI and/or provided data but did not participate in analysis or writing of this report. A complete listing of ADNI investigators can be found at: https://adni.loni.usc.edu/wp-content/uploads/how_to_apply/ADNI_Acknowledgement_List.pdf.

Data collection and sharing for the Alzheimer’s Disease Neuroimaging Initiative (ADNI) is funded by the National Institute on Aging (National Institutes of Health Grant U19 AG024904). The grantee organization is the Northern California Institute for Research and Education. In the past, ADNI has also received funding from the National Institute of Biomedical Imaging and Bioengineering, the Canadian Institutes of Health Research, and private sector contributions through the Foundation for the National Institutes of Health (FNIH) including generous contributions from the following: AbbVie, Alzheimer’s Association; Alzheimer’s Drug Discovery Foundation; Araclon Biotech; BioClinica, Inc.; Biogen; Bristol-Myers Squibb Company; CereSpir, Inc.; Cogstate; Eisai Inc.; Elan Pharmaceuticals, Inc.; Eli Lilly and Company; EuroImmun; F. Hoffmann-La Roche Ltd and its affiliated company Genentech, Inc.; Fujirebio; GE Healthcare; IXICO Ltd.; Janssen Alzheimer Immunotherapy Research & Development, LLC.; Johnson & Johnson Pharmaceutical Research & Development LLC.; Lumosity; Lundbeck; Merck & Co., Inc.; Meso Scale Diagnostics, LLC.; NeuroRx Research; Neurotrack Technologies; Novartis Pharmaceuticals Corporation; Pfizer Inc.; Piramal Imaging; Servier; Takeda Pharmaceutical Company; and Transition Therapeutics. Plasma biomarker data were provided through ADNI by the respective assay developers (Fujirebio, Lilly, C2N Diagnostics, Janssen and Nulisa).

## Data availability

ADNI data are available to qualified researchers on application at adni.loni.usc.edu. Participant-level data can be obtained only through the ADNI/LONI Image and Data Archive after approval of a data use application, and under the ADNI Data Use Agreement the authors cannot redistribute them. Derived participant-level datasets (including the harmonized p-tau217 values) will not be shared by the authors; they may be made available only through ADNI-LONI or another NIA-designated repository, as determined by the ADNI study PI. Summary results supporting the findings are reported in the article.

## Code availability

The complete R code used for the analyses in this article is publicly available on GitHub via the link: https://github.com/Hassanghaith/adni-ptau217-harmonization

## Additional information

ADNI was launched in 2003 as a public-private partnership, led by Principal Investigator Michael W. Weiner, MD. The original goal of ADNI was to test whether serial magnetic resonance imaging (MRI), positron emission tomography (PET), other biological markers, and clinical and neuropsychological assessment can be combined to measure the progression of mild cognitive impairment (MCI) and early Alzheimer’s disease (AD). The current goals include validating biomarkers for clinical trials, improving the generalizability of ADNI data by increasing diversity in the participant cohort, and to provide data concerning the diagnosis and progression of Alzheimer’s disease to the scientific community. For up-to-date information, see adni.loni.usc.edu. Participant-level data were downloaded from the ADNI Laboratory of Neuro Imaging (LONI) Image and Data Archive (IDA) between October 2 and October 9, 2026.

## Supplementary Material

### eMethods 1

#### Covariates

Age was plasma date minus birth date and sex came from PTDEMOG. APOE ε4 carriage (≥ 1 ε4 allele) came from APOERES. BMI used weight from VITALS closest to the draw (within 365 days) and the participant’s median height, after removing implausible values. eGFR (CKD-EPI 2021 creatinine equation without race) [56] used serum creatinine from LABDATA (ADNI1/GO/2) and URMC_LABDATA (ADNI3/4), nearest sample within 365 days; no creatinine measurement was available within 365 days of the draw for Janssen participants.

Exploratory analyses used out-of-fold harmonized values (log10-transformed and standardized in the regression models): logistic regression for amyloid PET status (unadjusted and adjusted for age, sex, APOE ε4 and BMI), with the AUC gain estimated in the fitting sample; linear regression of the harmonized value in amyloid-negative participants on age, sex, BMI and eGFR (no eGFR for Janssen); and stratification by sex, age (<75 vs ≥75 years), BMI (<30 vs ≥30 kg/m²), eGFR (<60 vs ≥60 mL/min/1.73 m²) and APOE ε4, without re-deriving the cutoffs. Estimates and their 95% CI bounds (Wald for odds ratios, t-based for linear coefficients) were averaged over the 20 repeats; CIs for the AUC gain used 1,000 bootstrap resamples.

Other covariates. BMI ≥ 30 lowered sensitivity at the upper cutoff in all five platforms (for example, Fujirebio 67.3% vs 82.3%), women had higher specificity at the lower cutoff in all five (Fujirebio 78.9% vs 65.1%; negligible in Janssen), and APOE ε4 mainly changed amyloid prevalence (25–38% in non-carriers, 67–75% in carriers). Performance in every stratum is shown in eFigure 8. Janssen and Lilly strata are small, and the C2N strata include many samples at the detection limit.

#### Clinical data

Diagnosis (cognitively normal, mild cognitive impairment [MCI], dementia) came from DXSUM, which follows the ADNI Clinical Core criteria [14], using the visit nearest to the plasma draw within 365 days.

#### C2N detection limit

The limit of detection of the C2N pT217 assay is 1.3 pg/mL, and C2N imputed 0.65 pg/mL (half the limit) for samples below it (ADNI C2N methods document). This applied to 538 of 1,054 valid samples (all visits; 51.0%) and to 372 of the 721 participants matched to PET (51.6%); in these samples the %p-tau217 ratio reflects only npT217. The primary analysis retained them and used the ratio, which is the index defined for this assay; sensitivity analyses used pT217 concentration (imputed values treated as left-censored) and restricted the analysis to samples above the detection limit.

Among 721 C2N participants matched to PET, 372 (51.6%) had pT217 below the detection limit (imputed as 0.65 pg/mL); 11.0% of them were amyloid-positive vs 74.5% of the rest. In this group the %p-tau217 ratio carries no p-tau217 information (AUC 0.543). In the primary analysis these samples are retained with the ratio and mostly fall in the low zone: 26% of the 41 amyloid-positive participants below the detection limit were at or above the lower cutoff (3% above the upper cutoff). Excluding these samples would leave a cohort that is 74% amyloid-positive. Treating pT217 concentration as left-censored (sensitivity analysis) gave a lower out-of-fold AUC (Figure 4; 0.895 vs 0.905) but better agreement with Fujirebio (κ 0.68 vs 0.56) and a much smaller intermediate zone (5.6% vs 13.9%).

#### Reference standard

UC Berkeley amyloid PET was chosen because it is an in vivo measure of brain amyloid pathology available for most participants (alternatives such as CSF or autopsy were not available for most participants). Amyloid positivity was defined by the UC Berkeley PET core by applying tracer-specific thresholds to the cortical summary SUVR normalized to the whole cerebellum (florbetapir or florbetaben in the participants analyzed, with counts in eFigure 3; see the UC Berkeley Amyloid Processing Methods on LONI); these thresholds were set by the ADNI PET core and not derived by us. Amyloid PET followed the ADNI PET Core protocols: for florbetapir, 370 MBq (10 mCi ± 10%) was injected intravenously and a 20-minute brain scan started 50 minutes later (ADNI-2 Procedures Manual); florbetaben scans followed the corresponding ADNI PET Core protocol. The UC Berkeley pipeline coregistered each scan, at 6 mm resolution (a few older 8-mm scans were converted with published equations), to the closest structural MRI segmented with FreeSurfer v7.1.0 and computed the cortical summary SUVR normalized to the whole cerebellum; the positivity thresholds were 1.11 (florbetapir) and 1.08 (florbetaben) [16]. Scans that had not been quality-checked by the PET core (5 to 89 scans per platform) were retained; excluding them is one of the sensitivity analyses. Each plasma sample was paired with the closest PET scan within ±365 days; one pair per participant per platform. Records were linked across ADNI tables by the participant identifier (RID).

Results in the intermediate zone were reported as a separate category and were not forced into positive or negative. PET scans without an interpretable amyloid status were excluded (Figure 1). No clinical interventions between plasma sampling and PET were recorded, and adverse events were not assessed because no new procedures were performed.

#### Plasma assays

Fujirebio: Lumipulse G1200 immunoassay, singlicate (University of Pennsylvania). NULISA: NULISAseq CNS Disease Panel 120 on the ARGO HT system, reported in NPQ units (Banner Sun Health Research Institute). C2N: PrecivityAD2 LC-MS/MS; pT217 limit of detection 1.3 pg/mL. Janssen: p217+tau Simoa HD-X assay (Quanterix); LLOQ 0.0187 pg/mL. Lilly: electrochemiluminescent immunoassay on the MSD Sector Imager 600; LLOQ 0.131 U/mL.

The ADNI methods documents do not state whether laboratory personnel were blinded to amyloid PET results.

### eMethods 2

#### Quantile mapping: additional details

For each platform, quantiles of the transformed value (log10, or NPQ as reported for NULISA) were estimated at 49 levels (0.02–0.98) by intercept-only quantile regression (sample quantiles). When several levels gave the same quantile (the quantile-regression fit passes exactly through some observations), the mean of the tied levels (mid-quantile) was used. Values beyond the outermost levels were extrapolated with the local slope of the reference-versus-source quantile curves over the five outermost levels (limited to 0.2–5). For the mappings conditional on covariates, quantile regression with age and sex (and, in the second specification, diagnosis as two indicator variables) was fitted at the same 49 levels (R package quantreg), and each value was mapped through the quantile curves of its platform and of Fujirebio evaluated at the participant’s own covariate values; the Fujirebio values themselves were left unchanged.

For Lilly (and for the C2N concentration sensitivity analysis), values at or below the limit were treated as left-censored and assigned half the quantile level of the limit; the Lilly limit of quantification was approximated by the lowest measured value.

#### Cutoff targets

The 90% targets are consistent with published minimum performance recommendations for blood biomarker tests [45].

#### Sensitivity Analysis

Sensitivity analysis: same-participant quantile mapping. In the primary analysis, the quantile curve of each platform was estimated in the participants of that platform, which assumes comparable p-tau217 distributions across the platform cohorts. In an exploratory sensitivity analysis, the quantile mapping to the Fujirebio scale was instead built only from participants with both platforms measured, defined as in eFigure 2 (samples from both platforms ≤ 90 days apart, both linked to the same amyloid PET scan): 287 participants for Fujirebio–Nulisa and 707 for Fujirebio–C2N (%p-tau217 ratio, all samples). For each pair, intercept only quantile curves (49 levels, 0.02–0.98) of both platforms were fitted in these same participants, within the training folds only; test participants were then transformed and classified with the curves and cutoffs derived in the training participants. Unified cutoffs were defined as in the primary analysis (lower cutoff: largest value with mean sensitivity ≥ 90%; upper cutoff: smallest value with mean specificity ≥ 90%), but as the mean across three platforms (Fujirebio, C2N, Nulisa). The same participant level, stratified 5-fold cross-validation (identical folds) was repeated 20 times. As the comparator, the primary method (quantile curves fitted in each platform’s own cohort) was run on the same three platforms with the same cutoff definition and folds. Janssen and Lilly were not included because too few participants had samples from these platforms and from another platform measured close in time (eFigure 2)

---

**eFigure 1.**
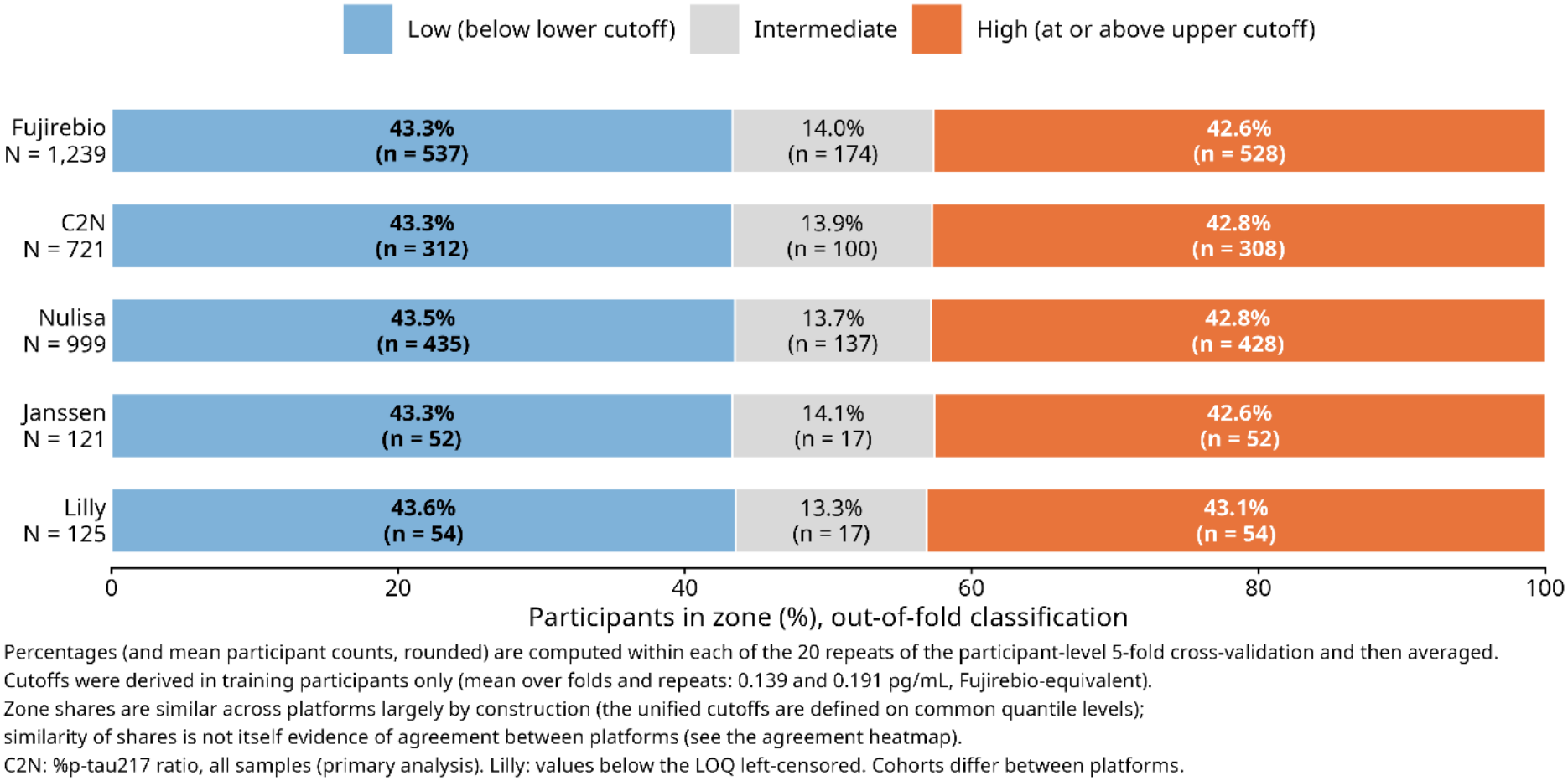
Distribution of participants across the unified p-tau217 zones, by platform. Percentage of participants classified as Low, Intermediate or High on the Fujirebio-equivalent scale after quantile mapping. Classifications are out-of-fold: in each of 20 repeats of participant-level, stratified 5-fold cross-validation, the quantile curves and unified cutoffs were derived in the training participants only and applied to the held-out participants. Percentages and mean participant counts (rounded) were computed within each repeat and averaged over the 20 repeats. C2N: %p-tau217 ratio, all samples; Lilly: values below the limit of quantification left-censored. Platforms were measured in different cohorts; the similar zone proportions arise largely from the common quantile-based definition of the cutoffs.

**eFigure 2.**
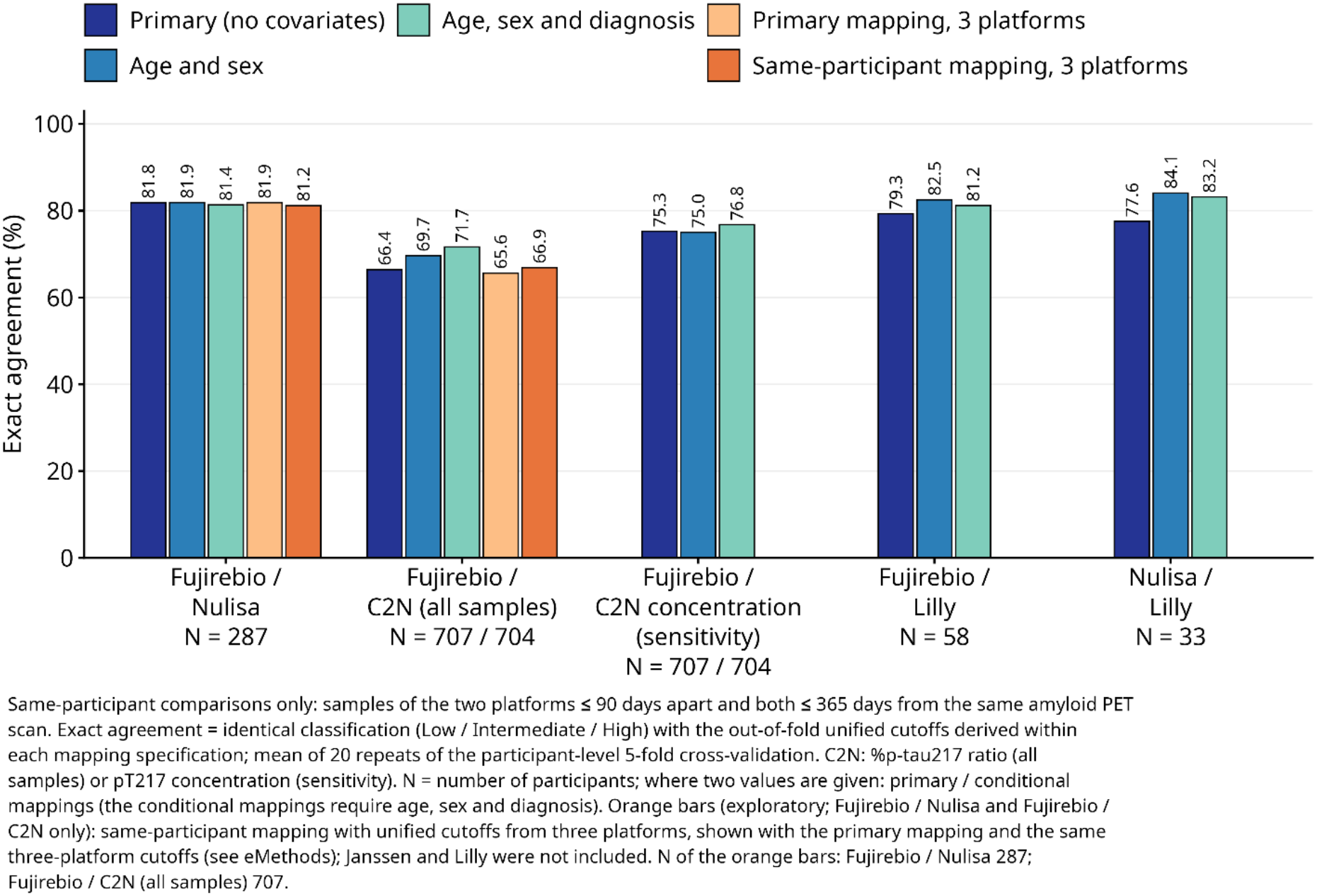
Agreement between platforms in the same participants under three mapping specifications. Exact agreement (%) between the classifications (Low / Intermediate / High) of each platform pair, for participants with samples from both platforms ≤ 90 days apart and ≤ 365 days from the same amyloid PET scan, with the mapping and the unified cutoffs derived without covariates (primary analysis), conditional on age and sex, or conditional on age, sex and diagnosis. Classification is out of-fold; values are means of 20 repeats of the participant-level 5-fold cross-validation and are printed above the bars. N = number of participants (primary / conditional mappings where they differ: the conditional mappings require age, sex and diagnosis, so participants without a diagnosis were excluded). C2N: %p-tau217 ratio (all samples) or pT217 concentration (sensitivity analysis). Orange bars (exploratory; Fujirebio / Nulisa and Fujirebio / C2N only): same-participant mapping with unified cutoffs from three platforms, shown with the primary mapping and the same three-platform cutoffs (see eMethods); Janssen and Lilly were not included. N of the orange bars: Fujirebio / Nulisa 287; Fujirebio / C2N (all samples) 707.

**eFigure 3.**
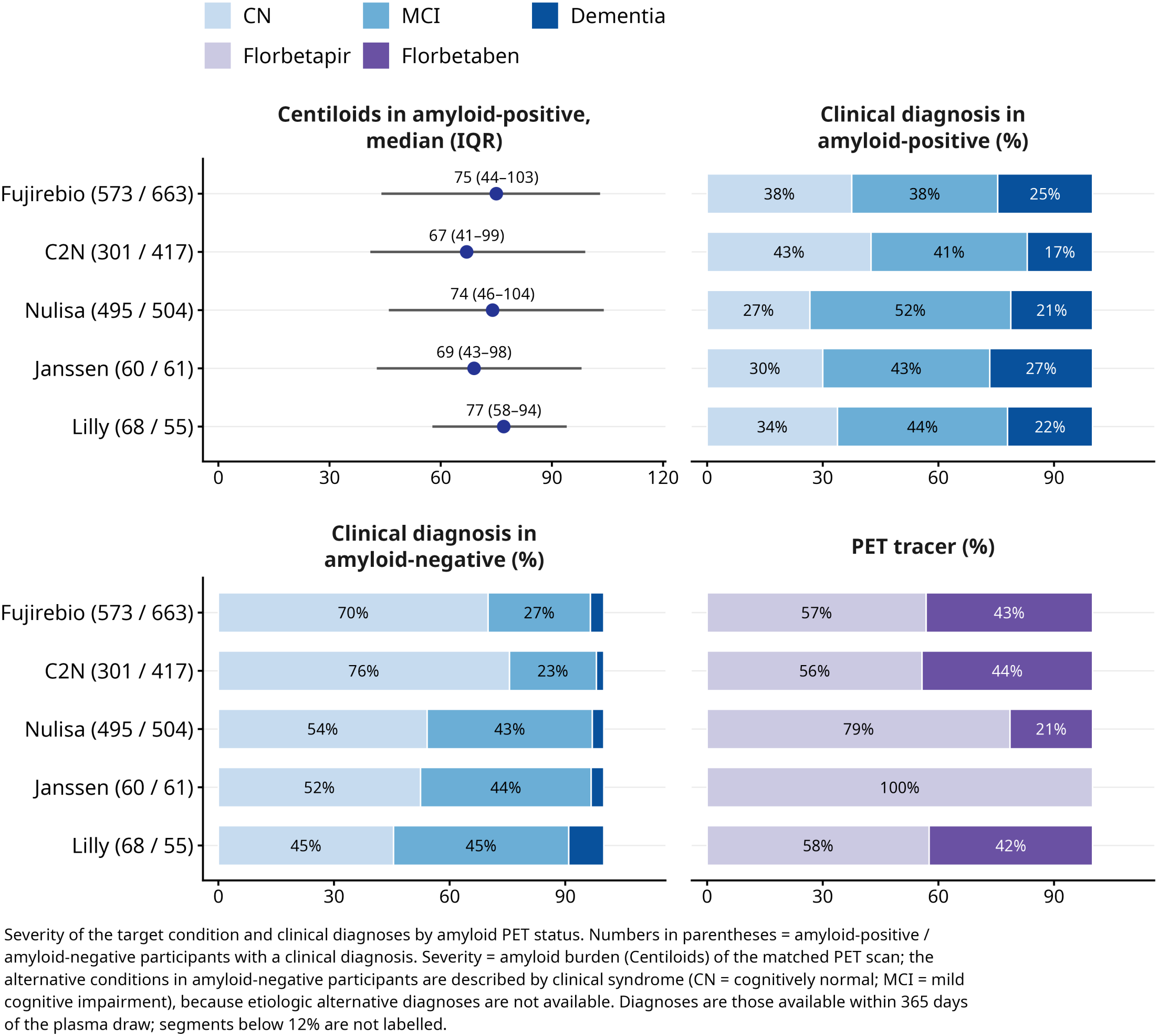
Severity of the target condition and clinical diagnoses by amyloid PET status. Participants analyzed on each platform. Severity of the target condition is expressed as the amyloid burden (Centiloids, UC Berkeley, whole-cerebellum reference) of the matched PET scan; the alternative conditions in amyloid-negative participants are described by clinical syndrome (CN = cognitively normal; MCI = mild cognitive impairment), because etiologic alternative diagnoses are not available in the analyzed ADNI files. Diagnoses available within 365 days of the plasma draw (participants without a diagnosis are not counted: Fujirebio 3, C2N 3, Lilly 2).

**eFigure 4.**
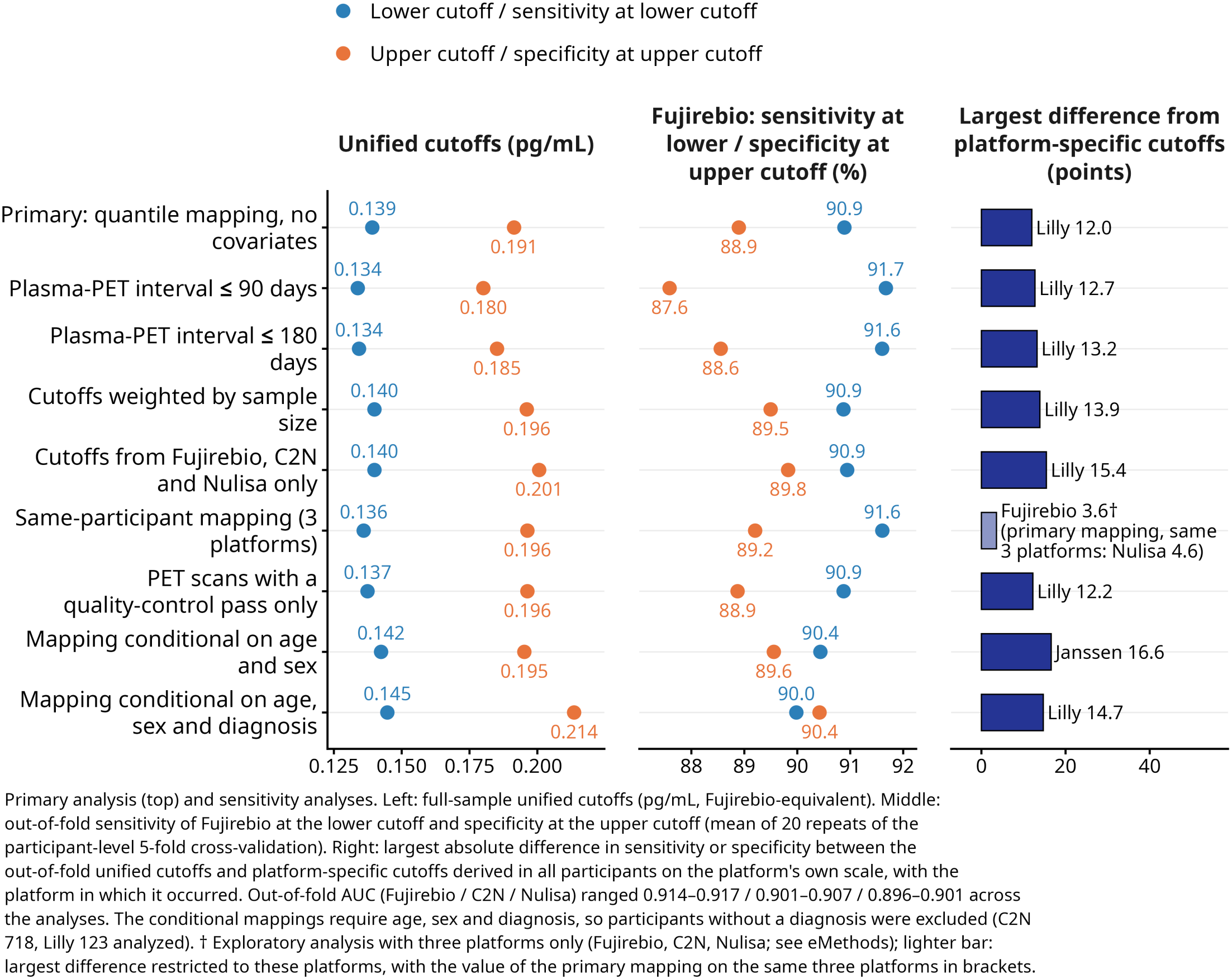
Sensitivity analyses of the unified cutoffs. Left: full sample unified cutoffs (pg/mL, Fujirebio-equivalent). Middle: out-of-fold sensitivity of Fujirebio at the lower cutoff (blue) and specificity at the upper cutoff (orange). Right: largest absolute difference (percentage points) in sensitivity or specificity between the out-of-fold unified cutoffs and platform-specific cutoffs derived in all participants on each platform’s own scale, with the platform in which it occurred. Out-of-fold estimates are means of 20 repeats of the participant-level 5-fold cross-validation (same design in all analyses). Out-of-fold AUC (Fujirebio / C2N / Nulisa) ranged 0.914–0.917 / 0.901–0.907 / 0.896–0.901 across the analyses. The conditional mappings require age, sex and diagnosis, so participants without a diagnosis were excluded (C2N 718, Lilly 123 analyzed). † Exploratory analysis with three platforms only (Fujirebio, C2N, Nulisa; see eMethods); the lighter bar shows the largest difference restricted to these platforms, with the value of the primary mapping on the same platforms in brackets. Agreement between platforms under the different mapping specifications is shown in eFigure 2.

**eFigure 5.**
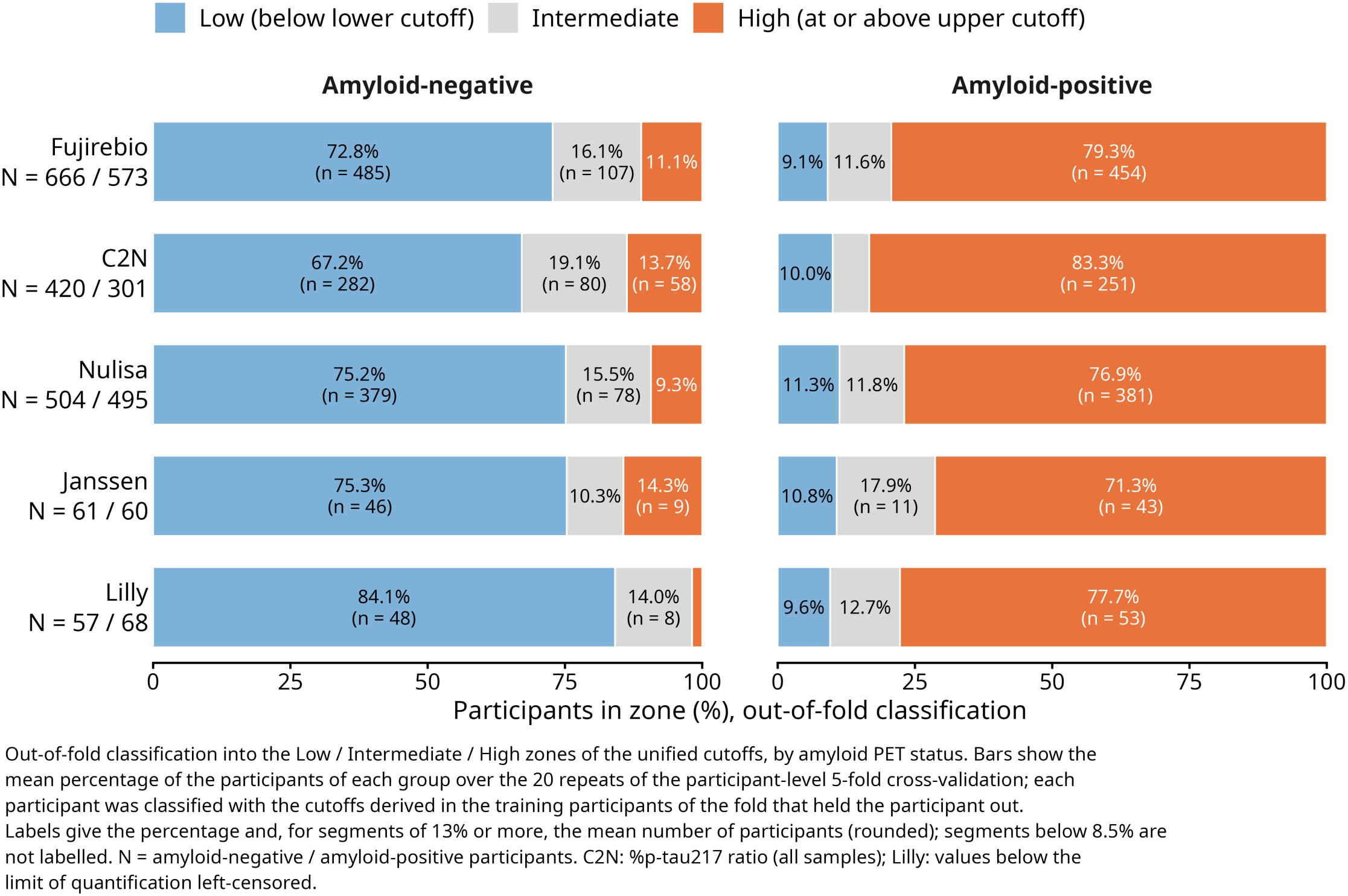
Cross-tabulation of the unified-cutoff zones by amyloid PET status (out-of-fold). Values are the mean number of participants (row %) over the 20 repeats of the participant-level cross-validation; each participant was classified with the cutoffs derived in the training participants of the fold that held the participant out. Rows sum to the number of participants in the stratum

**eFigure 6.**
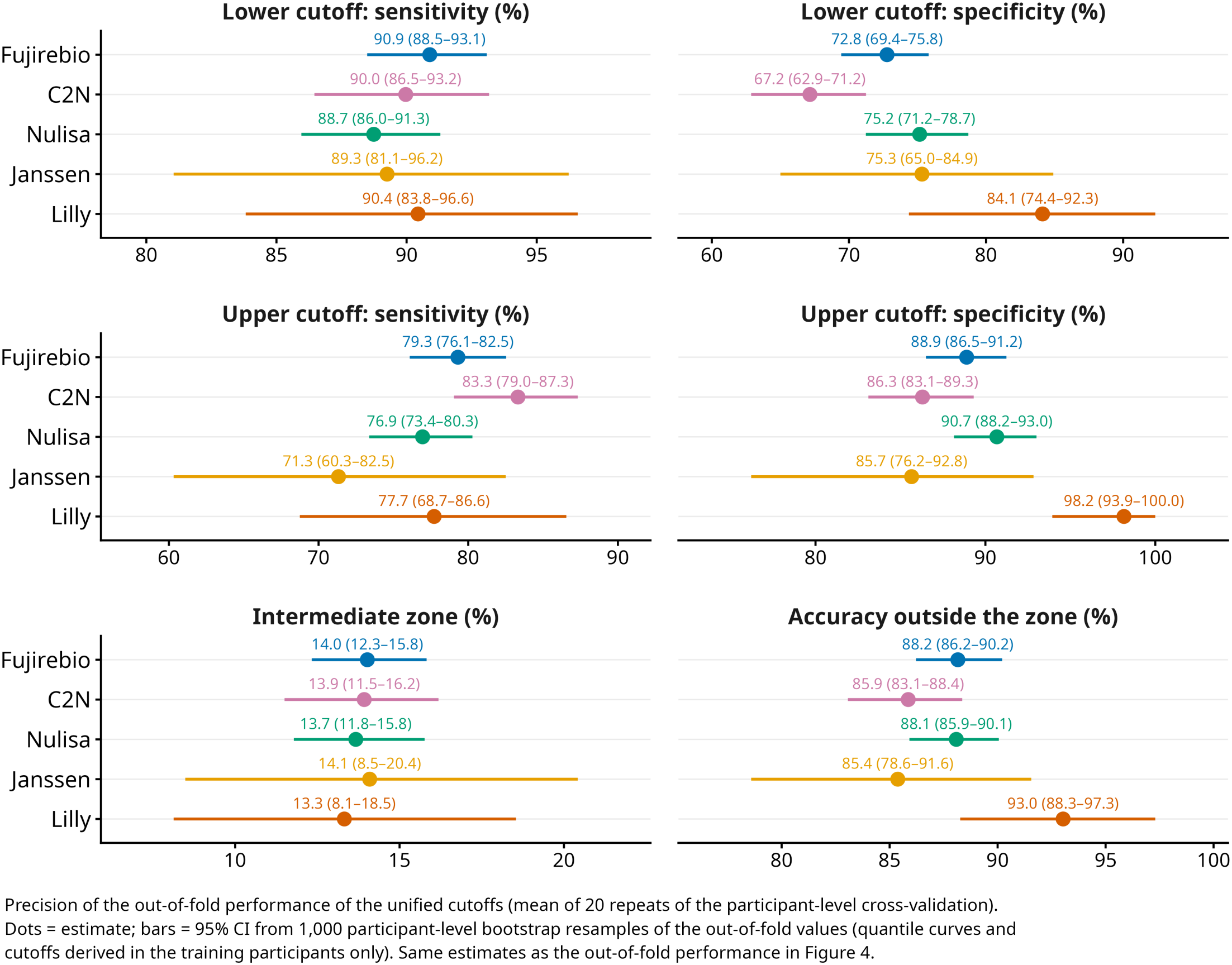
Precision of the out-of-fold performance of the unified cutoffs. Dots are estimates; bars are 95% CIs from 1,000 participant-level bootstrap resamples.

**eFigure 7.**
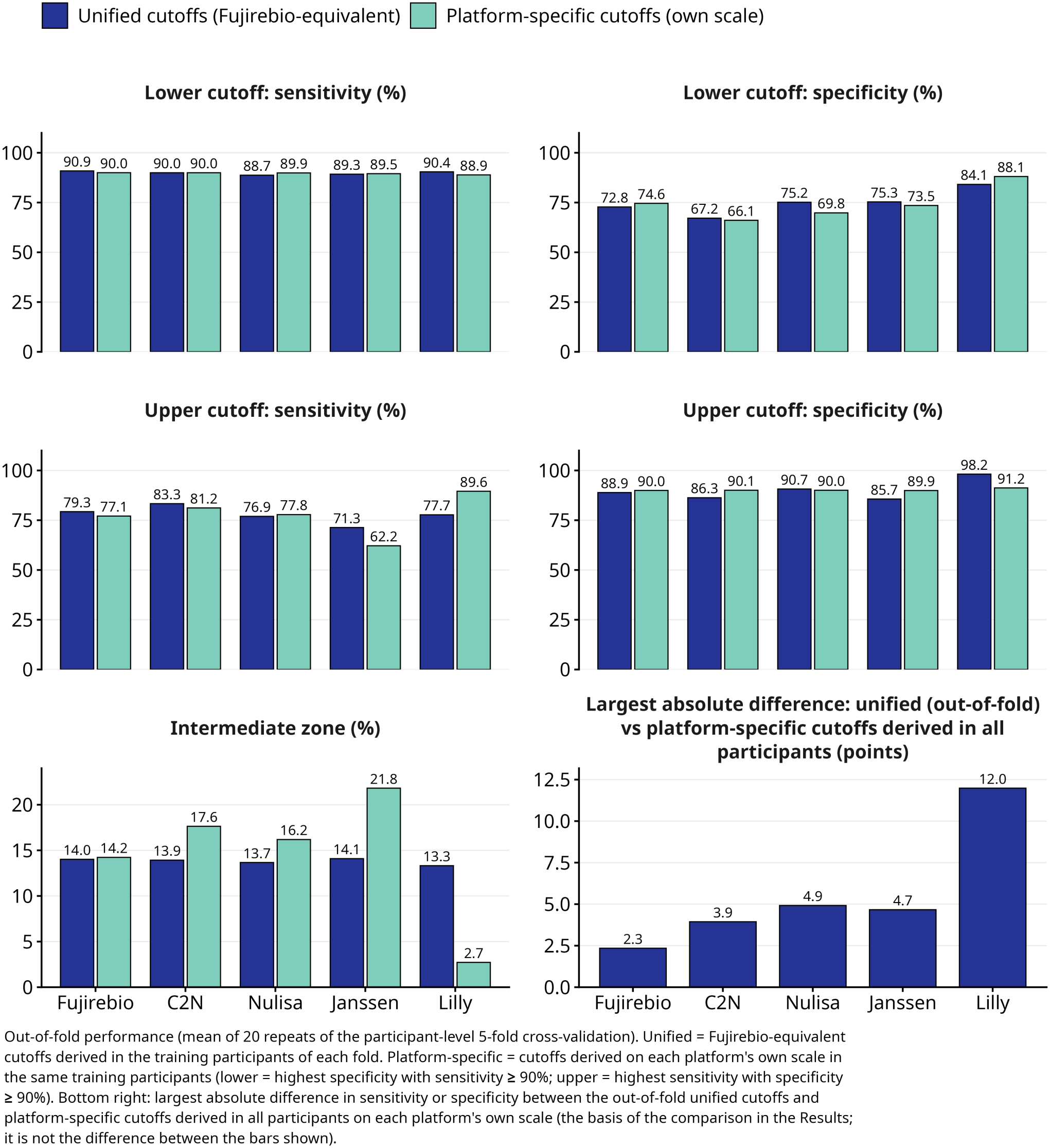
Out-of-fold performance of unified and platform-specific cutoffs. Unified = Fujirebio-equivalent cutoffs derived in the training participants of each fold. Platform-specific = cutoffs derived on each platform’s own scale in the same training participants (lower = highest specificity with sensitivity ≥ 90%; upper = highest sensitivity with specificity ≥ 90%). Values are out-of-fold estimates (mean of 20 repeats of the participant-level cross-validation). Largest absolute difference = largest difference between the sensitivity or specificity obtained with the unified and with the platform-specific cutoffs derived in all participants, at either cutoff.

**eFigure 8.**
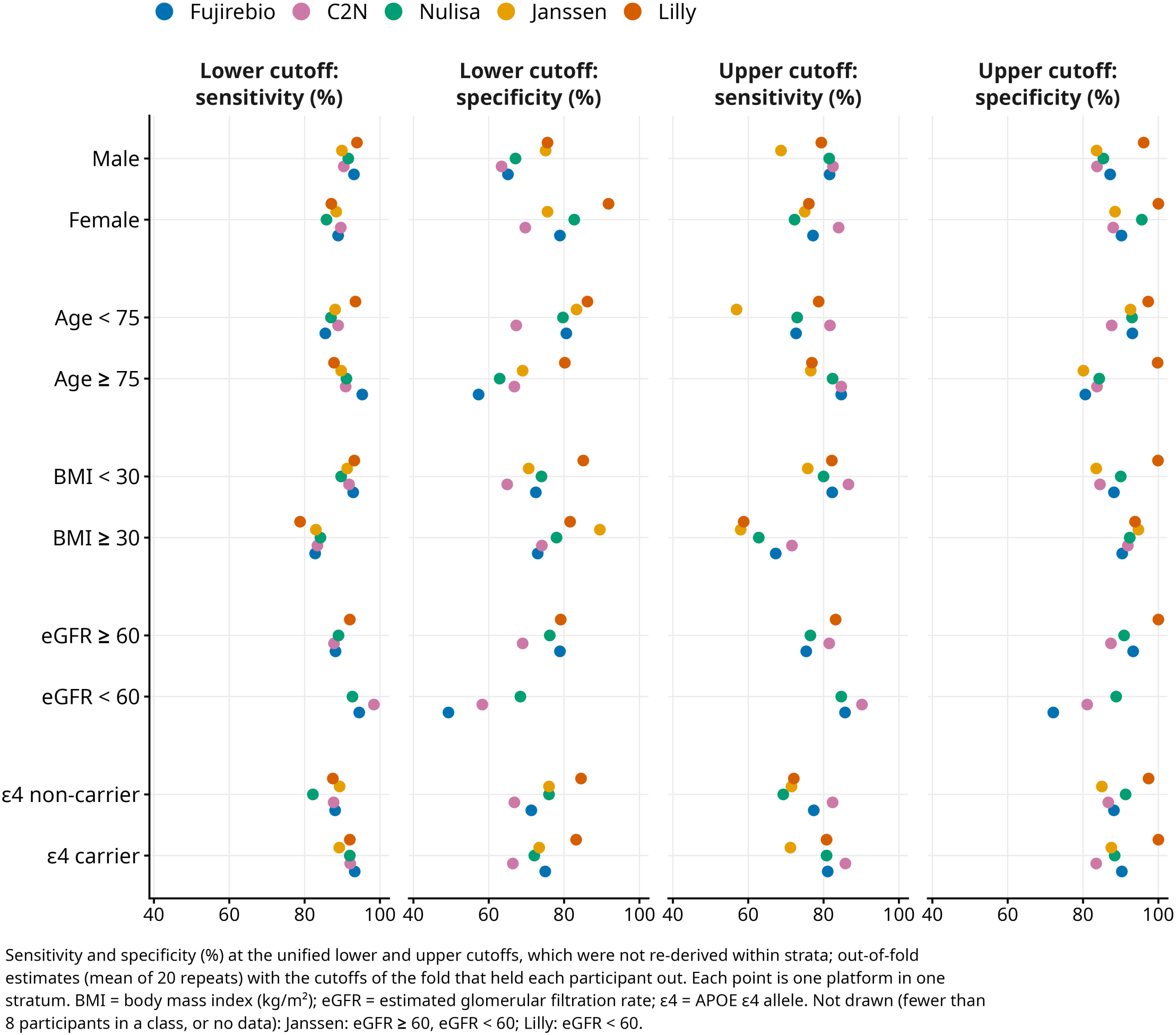
Performance of the unified cutoffs by covariate stratum. Values are sensitivity / specificity (%) at the unified lower and upper cutoffs, which were not re-derived within strata; out-of-fold estimates (mean of 20 repeats) using the cutoffs of the fold that held each participant out. Not estimable = fewer than 8 participants in a class. BMI = body mass index; eGFR = estimated glomerular filtration rate; ε4 = APOE ε4 allele.

