## Supplementary material for "Cross-platform harmonization of plasma p-tau217 by quantile mapping for amyloid PET status in the ADNI Cohort": STARD 2015 Checklist

| No. | Item (abridged) | Where reported / comment |
| --- | --- | --- |
| 1 | Identified as a diagnostic accuracy study | Abstract (Methods) |
| 2 | Structured abstract | Abstract |
| 3 | Background and intended use of the index test | Introduction |
| 4 | Objectives and hypotheses | Introduction (objective; no formal hypotheses prespecified) |
| 5 | Prospective or retrospective data collection | Abstract (retrospective study); Declarations: Registration and protocol |
| 6 | Eligibility criteria | Methods: Participants (valid p-tau217 result and usable amyloid PET within 365 days); eMethods. ADNI enrolment criteria not reported |
| 7 | How potential participants were identified | Methods: Participants (ADNI database) |
| 8 | Setting, location and dates | Methods: Participants (recruitment in the United States and Canada); PET and plasma collection dates; Additional information (ADNI) |
| 9 | Consecutive, random or convenience series | Methods: Participants (all eligible participants in the available ADNI files; no random sampling) |
| 10a | Index test, in sufficient detail to replicate | Methods: Plasma collection and analysis; Statistical analysis (quantile mapping); eMethods 1 (plasma assays); eMethods 2 |
| 10b | Reference standard, in sufficient detail | Methods: PET acquisition and analysis; eMethods |
| 11 | Rationale for the reference standard | eMethods |
| 12a | Index test positivity cutoffs; prespecified or exploratory | Methods: Statistical analysis (cutoffs post hoc, exploratory); Results: Unified cutoffs; eMethods (90% targets). Platform-specific cutoffs defined in eFigure 7 |
| 12b | Reference standard cutoffs; prespecified or exploratory | eMethods: Reference standard (1.11 florbetapir, 1.08 florbetaben; set by the ADNI PET Core, not derived by the authors) |
| 13a | Information available to index test performers | Methods: Statistical analysis (mapping did not use amyloid status; cutoffs were derived with it, in training participants during cross-validation); eMethods (ADNI documents do not state whether laboratory personnel were blinded to PET results). Availability of clinical information not reported |
| 13b | Information available to reference standard assessors | Methods: PET analysis (status generated independently of plasma results). Availability of clinical information not reported |
| 14 | Methods for estimating and comparing accuracy | Methods: Statistical analysis; eMethods |
| 15 | Handling of indeterminate results | eMethods (intermediate zone reported separately; PET scans without interpretable status excluded); Figure 1; Methods: Participants (below limits: C2N 51.6%, Lilly 33.6%) |
| 16 | Handling of missing data | Methods: Participants and Statistical analysis; Figure 1; eMethods (C2N and Lilly values below limits) |
| 17 | Analyses of variability in accuracy | Methods: Statistical analysis (subgroup analyses exploratory; sensitivity analyses); eMethods; Results; Figure 8; eFigures 2, 4 and 8 |
| 18 | Intended sample size | Methods: Participants (no formal sample size calculation) |
| 19 | Flow of participants (diagram) | Figure 1 |
| 20 | Baseline demographic and clinical characteristics | Methods: Participants; Table 1 |
| 21a | Severity of disease in those with the target condition | eFigure 3 |
| 21b | Alternative diagnoses in those without it | eFigure 3 (clinical syndrome only; etiologic diagnoses unavailable) |
| 22 | Time interval and interventions between tests | Methods: Participants (median 6-12 days); eMethods (no clinical interventions recorded) |
| 23 | Cross tabulation of index test by reference standard | eFigure 5 (percentages; counts not shown for every cell) |
| 24 | Estimates of accuracy and precision | Results; Figure 4; eFigure 6 |

| No. | Item (abridged) | Where reported / comment |
| --- | --- | --- |
| 25 | Adverse events | eMethods (not assessed; no new procedures) |
| 26 | Study limitations | Discussion |
| 27 | Implications for practice | Discussion; Conclusions |
| 28 | Registration number and registry | Declarations (not registered) |
| 29 | Where the protocol can be accessed | Declarations (no written protocol) |
| 30 | Funding and role of funders | Declarations: Funding (no external funding); Acknowledgments (ADNI funding) |

Checklist items are abridged from the STARD 2015 statement (Bossuyt et al.).
